# Self-calibrating whole-genome analysis of circulating tumor DNA

**DOI:** 10.64898/2026.12.27.26371543

**Authors:** Jun Hyeok Lim, Lucia Kim, Do-Eon Gu, Hye Young An, Ji Won Byun, Jeonghyun Shin, Gwang Seong Choi, Jongsuk Chung, Jeong-Seon Ryu, Hyun-Tae Shin

**Author notes:** Corresponding author: Hyun-Tae Shin.

## Abstract

Circulating tumor DNA marks residual cancer after treatment. We describe an analysis that measures it from standard whole-genome sequencing of plasma cell-free DNA, using markers taken from the patient’s own tumor and normal genomes. Three kinds of tumor evidence are counted in the plasma reads: single-nucleotide variants confirmed by both mates of a read pair, phased variant pairs and structural-variant junctions. The background rate is measured in the same plasma sample, at reference-homozygous positions of a shared panel counted with the same rule as the markers, and gives a decision threshold and a 95 % limit of detection (LoD95) for every sample. Of 902 blank measurements in 41 plasma samples of healthy donors, 4 were positive (0.44 %; 95 % upper bound 1.0 %). In a dilution series of one patient plasma sample the LoD95 fell from 29.7 parts per million (ppm) at 30× molecular depth to 8.1 ppm at 300×; in patient plasma samples its median was 79.1 ppm. Of 79 plasma samples from 48 patients with three cancer types, 41 were positive; of 74 evaluable for single-nucleotide variants, 33 were positive by these and by phased pairs or junctions, and 33 by neither. Allele fractions followed published tumor fractions in a prostate cancer cohort (r = 0.93; 13 plasma samples). The same analysis was applied to libraries from two sequencing platforms. The analysis needs no patient-specific assay and states a detection limit for each sample.

## Introduction

After treatment with curative intent, some patients carry residual cancer that imaging does not show. Circulating tumor DNA (ctDNA), the tumor-derived part of plasma cell-free DNA (cfDNA), is cleared from the blood quickly and follows tumor burden (1), and is detectable in most advanced and many localized cancers (2). Its detection after curative-intent treatment has been associated with later relapse in several cancer types (3–8), and ctDNA results have been used to decide on adjuvant therapy (9) and have identified the patients who benefit from it (10). Measuring this minimal residual disease (MRD) is difficult because the levels are low. In early-stage lung adenocarcinoma ctDNA is often below 100 ppm even before surgery (11); after resection it can make up a small fraction of one percent of plasma cfDNA, and in some patients it lies below the limits of the assays used (8, 12). A blood draw contains a limited number of genome copies, so at such levels a given mutated locus is often absent from the sample. Sensitivity therefore depends on the number of tumor markers examined as well as on the error rate of the measurement (12, 13).

Current tumor-informed assays meet this requirement with a bespoke panel. The tumor is sequenced, a set of somatic variants is selected, a patient-specific multiplex-PCR or capture panel is designed and synthesized, and each plasma sample is sequenced to great depth at these loci, usually in a central laboratory (13–15). Errors are suppressed by molecular barcodes and consensus chemistries, or by background models built from plasma samples of other individuals (16, 17). This design has produced most of the clinical evidence cited above. It has costs: an assay must be manufactured for each patient before the first plasma sample can be measured. In published cohorts, no panel could be built for some patients (18–20), in two of these cohorts because too few variants remained after selection (18, 19). The marker set is fixed when the panel is designed.

Whole-genome sequencing (WGS) of plasma takes another route: more markers instead of more depth. A tumor genome holds thousands of somatic variants, and evidence summed over all of them at moderate depth can reveal tumor fractions that no single locus shows (21–23). Rearrangement junctions and phased variants have also been used as patient-specific markers with low background (24–26). Other dependencies remain. Several whole-genome methods judge the plasma signal against an error model or a classifier derived from, or trained on, plasma samples of other individuals (21, 22). Others reach low error rates with error-corrected library or sequencing chemistries, each validated on a single sequencing platform (27, 28). Background errors in sequencing vary with sample handling and library preparation (29, 30). A reference built from one set of samples must therefore be shown to hold for each new protocol.

We asked whether each plasma sample can serve as its own reference. The markers and the background are specific to the individual: the somatic variants of the patient’s own tumor, and the background measured in the patient’s own plasma sample. An earlier account of this approach was presented as a meeting abstract (31). Three kinds of tumor evidence were counted in plasma WGS reads, with markers taken from the patient’s tumor and matched-leukocyte genomes: single-nucleotide variants (SNVs) confirmed by both mates of a read pair (consensus SNV, cSNV), phased pairs of SNVs on one molecule (cis-SNV) and structural-variant (SV) junctions. cfDNA is protected by nucleosomes and its fragments are short (32), so the two mates of a read pair often cover the same bases. Agreement of overlapping mates has been used before to suppress sequencing errors (33–35), and other methods estimate an error rate for each sample (35), or an error rate and a detection limit in the ctDNA module of an open-source cancer-genome pipeline (36). Here, the cSNV background is measured in the plasma sample under test, at positions of a shared panel that are homozygous reference in the patient, counted with the same rule as the markers. The decision threshold and the 95 % limit of detection (LoD95) are computed for each sample from this background and from the number of informative molecules. No panel of normals is used; a single mixed-DNA alignment control serves only to filter alignment artifacts, and matched leukocytes remove germline variants and clonal hematopoiesis (37). The analysis therefore needs neither a bespoke reagent nor a reference cohort and runs as a software container.

We first describe the method, the background by substitution class and the limit of blank (LoB) in healthy-donor plasma samples (Fig. 1). We then report quantification, the limit of detection in a dilution series and its relation to the number of informative molecules (Fig. 2), and show that the kinds of evidence draw on classes of somatic variation whose abundance differs between cancer types (Fig. 3) (38, 39). Finally, we apply the analysis to plasma samples of patients with three cancer types, compare the results in two public cohorts with the published analyses of the same samples (Fig. 4), and apply the same analysis to libraries from two sequencing platforms (Fig. 5). The cohorts are small and were analyzed retrospectively; the study does not test clinical utility.

**Figure 1.**
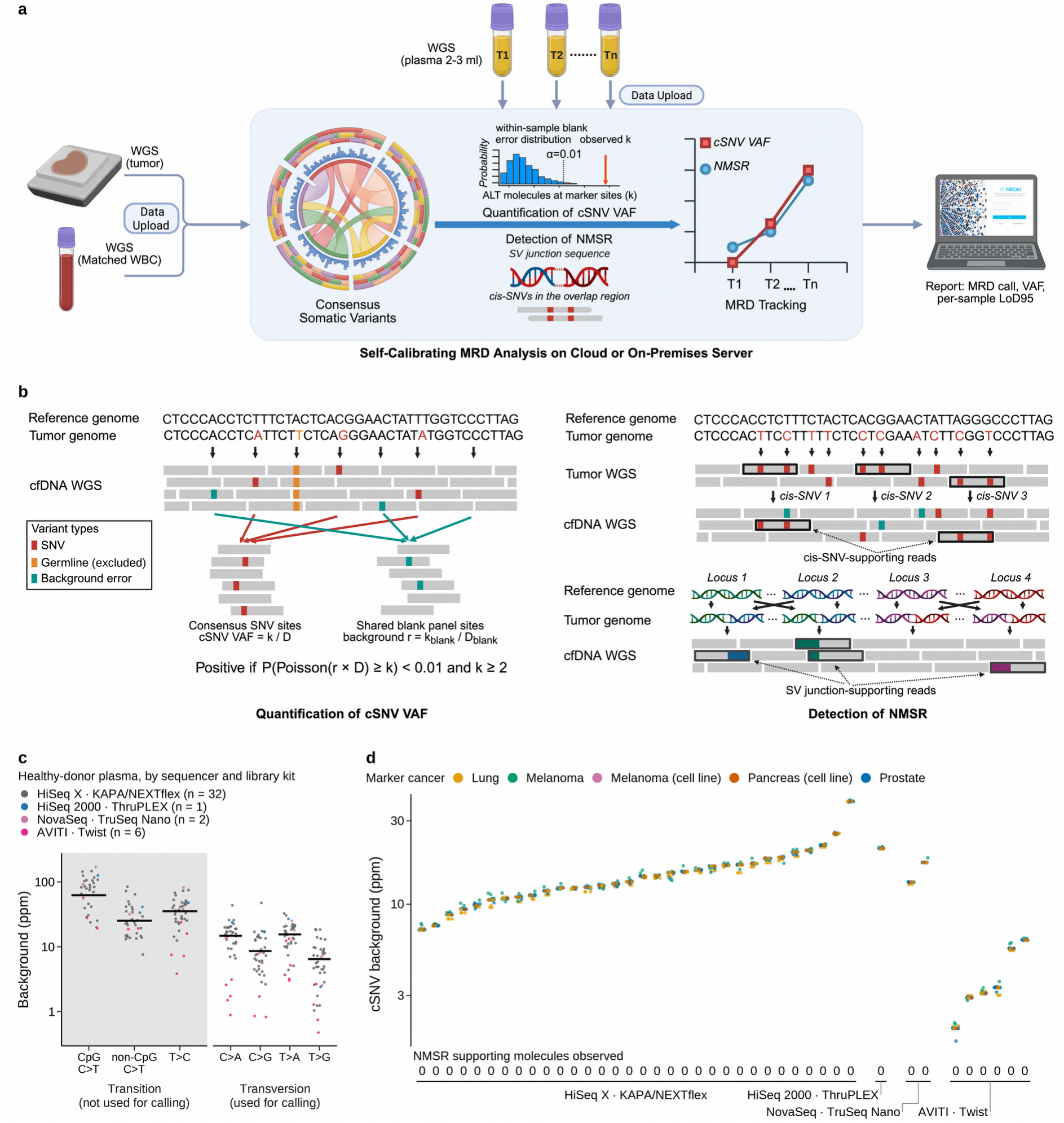
A whole-genome analysis in which every plasma sample measures its own background. **a**, Workflow. Whole-genome sequencing (WGS) data of the tumor, the matched leukocytes and each plasma sample are analyzed by one software. Each plasma sample is tested in two channels: the consensus single-nucleotide-variant (cSNV) variant allele fraction (VAF), against a blank measured in the same sample, and normalized MRD-supporting reads (NMSR; MRD, minimal residual disease), from structural-variant (SV) junctions and phased variant pairs (cis-SNVs). **b**, What is counted. Left, cSNV: molecules carrying the tumor allele (k) among the informative molecules at the marker sites (D), and the background rate r at the sites of a shared blank panel in the same plasma sample; the rule printed is the unweighted form of the test, with r taken at its 95 % upper bound (Methods). Right, NMSR: plasma reads carrying both variants of a phased pair (top) or spanning a tumor-specific junction (bottom). **c**, Background by substitution class at the blank panel in healthy-donor plasma samples (n = 41). Points, individual plasma samples; bars, pooled background. Gray area, transitions (not used for calling). Colors, sequencer and library kit. **d**, Limit of blank. Marker sets of 22 tumors applied to 41 healthy-donor plasma samples (902 measurements). Columns, plasma samples, grouped by sequencer and library kit; points, 95 % upper bound of the cSNV background of each measurement, colored by the cancer type of the marker set. Row of numbers, NMSR-supporting molecules observed in each plasma sample.

**Figure 2.**
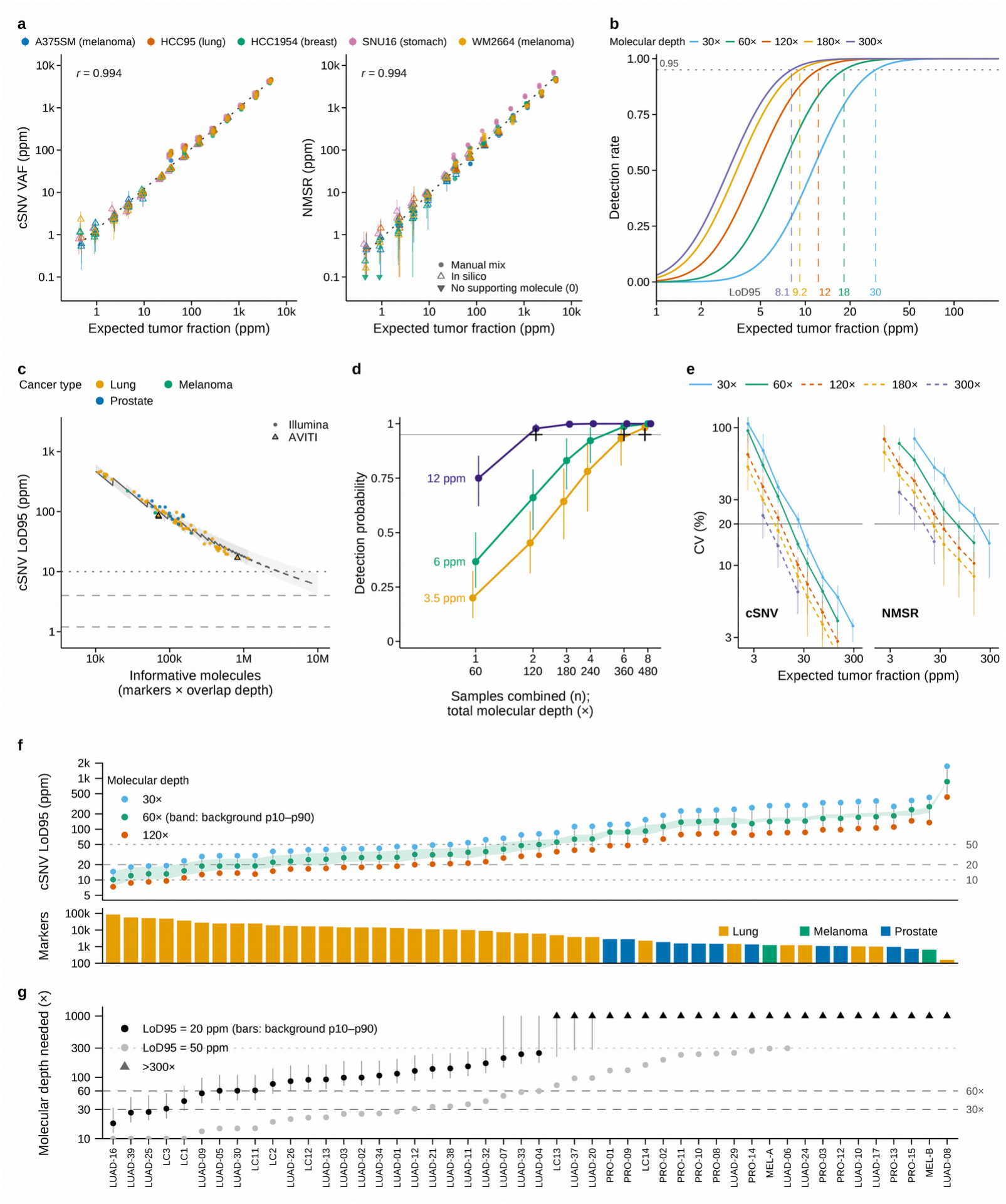
Tumor fraction is quantified, and the limit of detection is set by informative molecules and depth. **a**, Expected tumor fraction against background-subtracted cSNV VAF (left) and NMSR (right) in mixtures of five cancer cell lines (colors). Filled circles, manual dilutions; open triangles, in-silico dilutions (mean and bootstrap 95 % interval); downward triangles, no supporting molecule. Dotted line, Deming regression; r, Pearson correlation of the logarithms. **b**, Detection rate of the cSNV channel against expected tumor fraction in the in-silico dilution of one patient plasma sample into tumor-free plasma samples (872 mixtures). Curves, probit regression at each molecular depth (colors); dashed vertical lines, 95 % limit of detection (LoD95). **c**, Per-sample cSNV LoD95 against informative molecules (markers × overlap depth) of each patient plasma sample. Points, Illumina (n = 74); triangles, AVITI (n = 3); colors, cancer type. Gray line and band, LoD95 expected for the median and for the 10th to 90th percentile of the cohort background. Dotted line, 10 ppm; dashed lines, median per-sample LoD95 of two tumor-informed assays (69). **d**, Detection probability when n mixtures of 60× from the dilution series of **b** are combined (x, number combined and total molecular depth). Colors, expected tumor fraction; bars, 95 % intervals; crosses, smallest n reaching 0.95. **e**, Coefficient of variation (CV) of the measured tumor fraction across replicate in-silico cell-line mixtures, for cSNV (left) and NMSR (right). Colors, molecular depth; bars, bootstrap 95 % intervals; horizontal line, CV = 20 %. **f**, Calculated cSNV LoD95 of each patient (n = 48) at molecular depths of 30×, 60× and 120×, from the patient’s number of markers (bars below; colors, cancer type) and the median background of the cohort. Band, 10th to 90th percentile of the background at 60×. **g**, Molecular depth needed to reach a LoD95 of 20 ppm (black) or 50 ppm (gray) for each patient, in the order of **f**. Bars, 10th to 90th percentile of the background; triangles, more than 300×.

**Figure 3.**
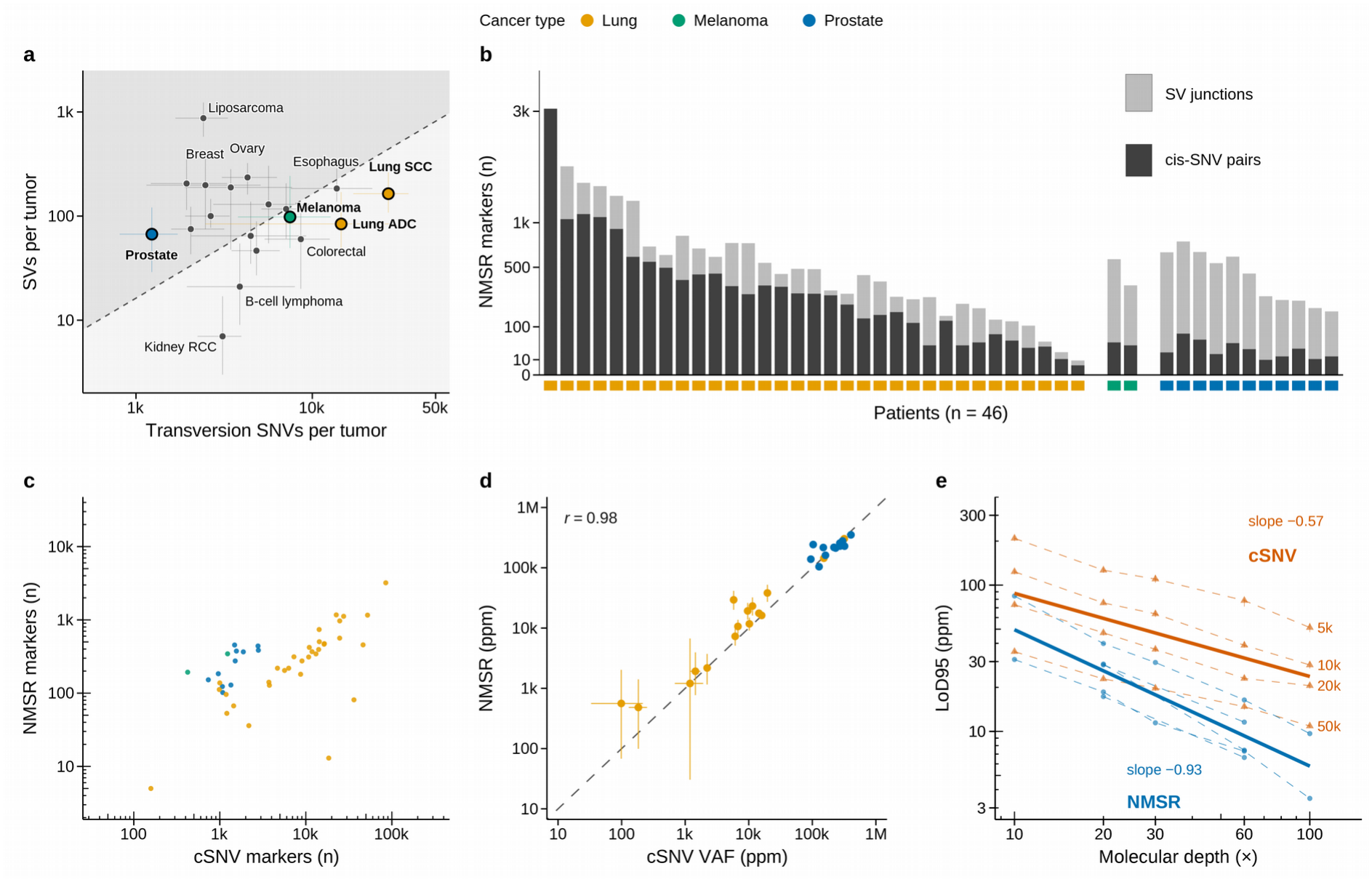
The two channels draw on different classes of somatic variation. **a**, Somatic SVs against somatic transversion SNVs per tumor in public pan-cancer whole genomes (2,526 tumors of 33 cancer types). Points, median per cancer type; bars, interquartile range. Dashed line, median ratio over all tumors. Colored points, the cancer types of this study. **b**, Number of NMSR markers of each patient (n = 46). Dark, phased (cis-SNV) pairs; light, SV junctions. Colored squares, cancer type. **c**, cSNV markers against NMSR markers of the same patients; colors, cancer type. **d**, cSNV VAF against NMSR in plasma samples positive in both channels and sequenced with 2 × 150-bp reads (n = 29). Bars, 95 % intervals; dashed line, y = x; r, Pearson correlation of the logarithms. **e**, LoD95 against molecular depth in the in-silico cell-line mixtures. Bold lines, power-law fit of each channel (blue, NMSR; orange, cSNV; slope printed). Thin dashed lines, individual cell-line marker sets (NMSR) and fixed numbers of transversion markers (cSNV; labels at right).

**Figure 4.**
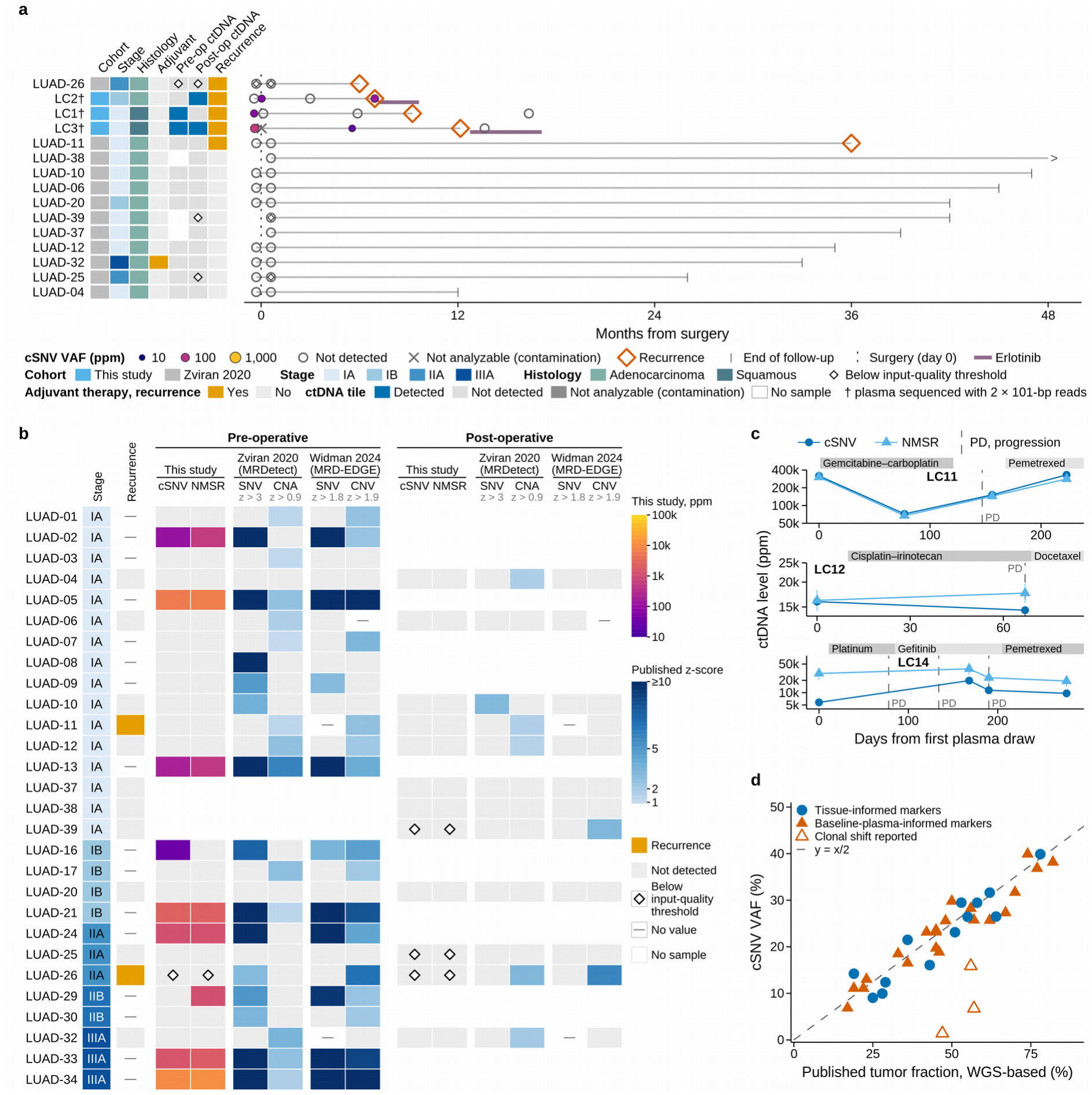
Results in patient plasma samples: surgery, published analyses of the same samples, treatment and published tumor fraction. **a**, Plasma samples before and after surgery in 15 patients with resected non-small-cell lung cancer (33 plasma samples). Tiles, patient characteristics and results; timeline, months from surgery. Filled circles, cSNV-positive plasma samples (color and size, cSNV VAF); open circles, not detected; ×, not analyzable; small diamond, plasma sample below the input-quality criterion; orange diamonds, recurrence; bars, erlotinib treatment after recurrence; ticks, end of follow-up (in patients with recurrence the line ends at the recurrence, and later plasma samples and treatment are shown beyond it). †, plasma samples sequenced with 2 × 101-bp reads. **b**, Pre- and post-operative plasma samples of the public lung cohort (28 patients) in this study (cSNV and NMSR; color, level in ppm) and in two published analyses of the same plasma samples (21, 22; color, published z-score, with the published threshold under each column). Gray, not detected; diamond, below the input-quality criterion; "–", no value; white, no sample. **c**, Serial plasma samples of 3 patients with stage IV lung cancer on systemic therapy. Circles, cSNV VAF; triangles, NMSR; bars, 95 % intervals. Dashed vertical lines (PD), radiological progression; gray strips, treatment lines. **d**, cSNV VAF against the published tumor fraction of plasma samples of the metastatic prostate cancer cohort (47). Circles, markers from a tissue biopsy (n = 13); triangles, markers from the baseline plasma sample of the patient (n = 24; open, plasma samples with a reported change of the dominant clone). Dashed line, y = x/2.

**Figure 5.**
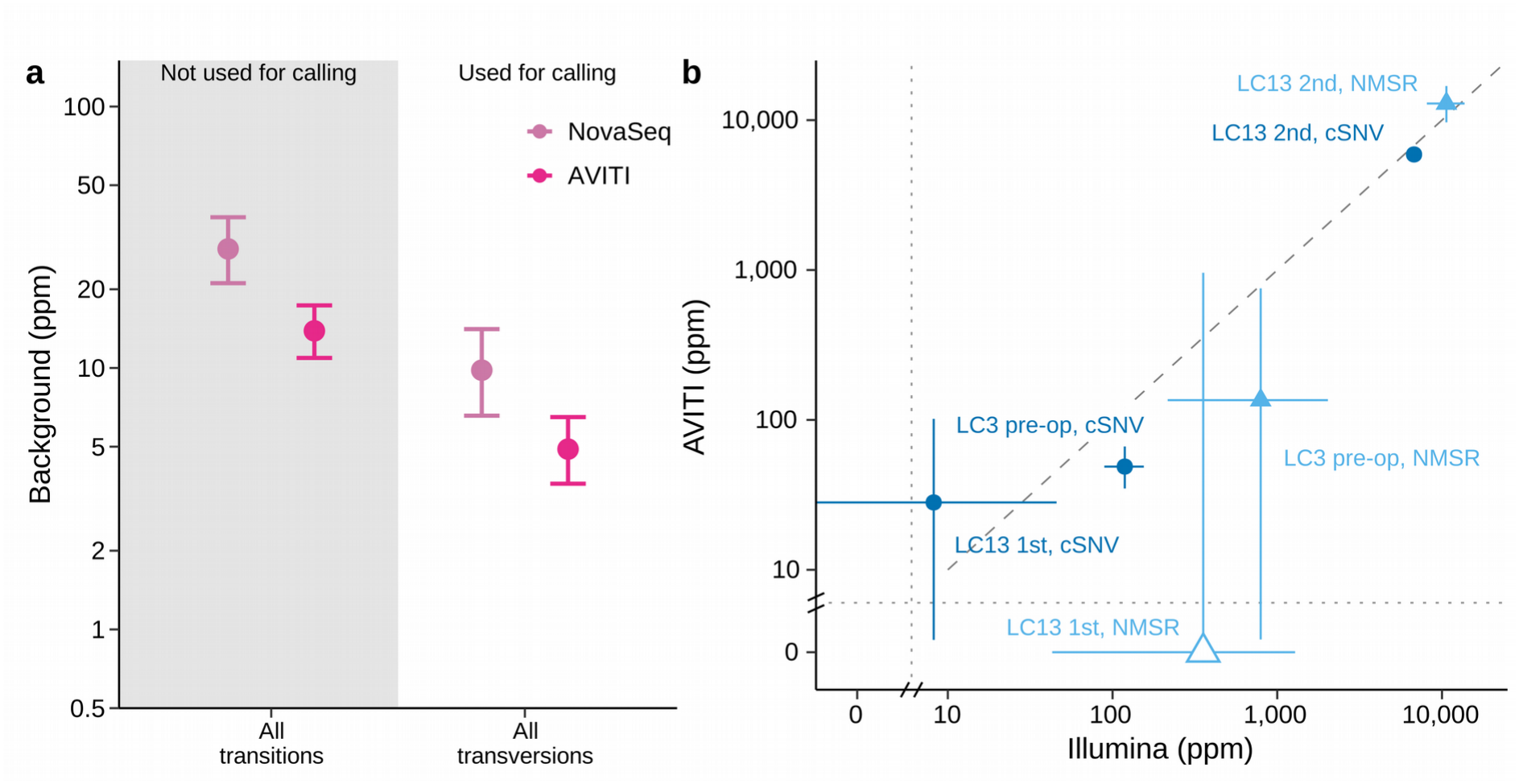
The same analysis applied to two sequencing platforms. **a**, Background at the blank panel in plasma samples of one healthy donor sequenced on NovaSeq 6000 and on AVITI (two blood draws, with different library kits and read lengths), pooled over transitions (gray area, not used for calling) and over transversions. Bars, 95 % intervals. **b**, Plasma samples of two patients sequenced on an Illumina instrument (x) and on AVITI (y): LC13, two blood draws; LC3, one pre-operative draw. Circles, cSNV VAF; triangles, NMSR; open triangle, zero (axes broken to include zero). Bars, 95 % intervals; dashed line, identity.

## Results

### Three kinds of tumor evidence are counted in plasma against a background measured in the same sample

Whole-genome sequencing (WGS) data of tumor, matched leukocytes and plasma cell-free DNA (cfDNA) were analyzed with one software, MRDid, which runs on a local server or as a cloud service on Amazon Web Services (AWS) (Fig. 1a). Markers were derived once from each tumor–normal pair, and every plasma sample was read for three kinds of evidence of circulating tumor DNA (ctDNA) (Fig. 1b). The first is the consensus single-nucleotide variant (cSNV): a somatic transversion counted only in molecules in which both mates of the read pair carry the variant. The second and third are phased pairs of variants on one molecule (cis-SNV) and structural-variant (SV) junctions, which are reported together as normalized MRD-supporting reads (NMSR; MRD, minimal residual disease). The cSNV background was not taken from other individuals. It was measured in the same plasma sample at a fixed panel of positions that are homozygous reference in the patient, and the number of supporting molecules was tested against this in-sample background (Methods).

The background was first measured by substitution class in 41 healthy-donor plasma samples of four sequencing groups (Fig. 1c). Pooled over all plasma samples, the background of the four transversion classes was between 6.5 parts per million (ppm; T>G) and 15.5 ppm (T>A). The transition classes were higher: 25.2 ppm for C>T outside CpG dinucleotides, 35.4 ppm for T>C and 62.4 ppm for C>T at CpG. Only transversions were therefore used for calling.

The limit of blank (LoB) was measured by applying the marker sets of 22 tumors to 41 plasma samples of healthy donors, with the complete procedure and decision rule (902 blank measurements; Fig. 1d, Supplementary Table S1). The cSNV channel was positive in 4 measurements (0.44 %; exact one-sided 95 % upper bound 1.0 %); the nominal level of the test is 1 % per sample. The false positives occurred in four different plasma samples and with marker sets of three cancer types (lung 1 of 246, melanoma 2 of 123, prostate 1 of 451). By platform, the counts were 3 of 704 for HiSeq X, 0 of 22 for HiSeq 2000, 0 of 44 for NovaSeq and 1 of 132 for AVITI (the HiSeq 2000 and NovaSeq groups comprise one or two plasma samples each and bound the rate only loosely). No NMSR-supporting molecule was observed in any blank measurement (0 of 902; upper bound 0.33 %). The class factors that scale the expected background are constants, estimated from the blank measurements of 36 of these plasma samples. After the factors had been fixed, they were applied to plasma samples that had not been used to estimate them: 3 plasma samples of patients of the public lung cohort, sequenced on an Illumina instrument and tested against the marker sets of other individuals (0 of 66 measurements positive), and the other five healthy-donor plasma samples, sequenced on AVITI (1 of 110 measurements positive). In cross-validation, in which the factors were re-estimated without the tested marker set or without the tested plasma sample, 4 of 902 (0.44 %; upper bound 1.0 %) and 4 of 902 (0.44 %; upper bound 1.0 %) held-out runs were positive, respectively (Methods).

The background itself was not uniform (Fig. 1d). Its upper bound had a median of 13.1 ppm over all blank measurements; the median of a plasma sample was 3.2 ppm in the AVITI plasma samples and 20.9 ppm in the HiSeq 2000 plasma sample, and the HiSeq X plasma samples covered a wider range still. Pooled over all blank measurements, the ratio of observed to expected background molecules at the marker positions was 1.01 (95 % interval 0.95–1.09), and its interval included 1 in 33 of the 41 plasma samples taken singly (Supplementary Fig. S1). In single blank measurements the observed counts followed the expected counts over three orders of magnitude, with 876 of 902 measurements inside the central 95 % Poisson range and 854 molecules observed in total against 842 expected (Supplementary Fig. S2); measurements with low expected counts showed somewhat more molecules than expected, and the false-positive rate of the decision rule is therefore taken from the blank study itself (Supplementary Table S1). The background thus differed several-fold between plasma samples, whereas the false-positive rate was estimated only for all plasma samples pooled, not for each plasma sample.

### Tumor fraction is quantified, and the limit of detection follows the number of informative molecules

Quantification was tested with five cancer cell lines, as manual dilution mixes (120 measurements per channel) and as in-silico dilutions (Fig. 2a; Supplementary Table S2). In both channels the measured level followed the expected tumor fraction over the range tested (Pearson r of the logarithms 0.99 for cSNV and 0.99 for NMSR, manual and in-silico dilutions together); the expected tumor fraction is the mixing fraction multiplied by the VAF of the markers in the pure line, that is, an expected VAF. In the manual dilutions the background-subtracted cSNV VAF agreed with the expected value down to a mixing fraction of 1:1,600 (median ratio 0.89–0.99) and exceeded it at lower fractions (up to 2.2 at 1:12,800), whereas NMSR stayed near the expected value (1.0–1.3). The NMSR values of one line, SNU16, lay above those of the other lines, as expected for junctions in amplified segments (Methods).

Analytical sensitivity was measured in a dilution series in which the pre-operative plasma sample of one patient of the public lung cohort was mixed in silico into a pool of 13 tumor-free plasma samples at molecular depths of 30× to 300× (872 mixtures; Fig. 2b; Supplementary Table S3). Each mixture was judged like a patient plasma sample. Plasma depth is given throughout as molecular depth, the number of distinct cfDNA molecules that cover a position after removal of duplicates, the two mates of a read pair counting as one molecule. It is lower than the mean read depth commonly reported, which counts the overlapping parts of the two mates twice: in the plasma libraries of this study the molecular depth was a median of 0.66 times the mean read depth with 2 × 150-bp reads (range 0.55– 0.76) and 0.85–0.98 times with 2 × 101-bp reads, so that with 2 × 150-bp reads a molecular depth of 60× corresponds to a mean read depth of about 90×. On the scale of the expected tumor fraction, the 95 % limit of detection (LoD95) of the cSNV channel was 29.7 ppm (95 % confidence interval 23.9– 36.9) at 30×, 18.2 ppm (15.3–21.8) at 60×, 12.2 ppm (10.0–15.0) at 120×, 9.2 ppm (7.5–11.3) at 180× and 8.1 ppm (6.7–9.8) at 300×.

In patients, the limit of detection is a property of each plasma sample. That the sensitivity of a tumor-informed measurement can be estimated for each sample from the number of reads covering the patient’s mutations was shown for patient-specific capture sequencing, in which the limit of detection of a sample was taken as the reciprocal of the number of those reads and the detection threshold was set from mutations of other patients (13). The LoD95 reported here is defined differently. It is the tumor-derived VAF at which the decision rule, applied to that plasma sample, gives a positive result with probability 0.95; it therefore depends on the background measured in the same plasma sample as well as on marker count and depth, and it is not used to make the call. It states the level down to which a negative result was examined. The per-sample LoD95 of the cSNV channel fell with the number of informative molecules, that is, markers multiplied by overlap depth, the counterpart for overlapping read pairs of the informative reads of that earlier method (Fig. 2c): on logarithmic axes the slope was −0.80 over the 74 plasma samples sequenced on Illumina instruments. Their median LoD95 was 79.1 ppm (range 16.7–7,100); 65.0 ppm in lung and 87.9 ppm in prostate cancer. The 3 plasma libraries sequenced on AVITI had LoD95 values of 17.0, 82.1 and 86.0 ppm (Supplementary Table S4).

Because the number of informative molecules scales with the number of markers, the depth needed for a given LoD95 differs widely between patients (Fig. 2f, g). When the LoD95 was calculated for each of the 48 patients from the number of markers, with the median background of the cohort, its median was 79 ppm at a molecular depth of 30×, 49 ppm at 60× and 30 ppm at 120× (ranges 15–1,740, 10–865 and 7.4–429 ppm). A LoD95 of 20 ppm was reached by 4 patients at 30×, 9 at 60× and 17 at 120×, all with lung cancer, and 23 patients would need more than 300×; 50 ppm was reached by 20, 25 and 30 patients. Of the 20 patients with at least 10,000 markers, 17 reached 20 ppm at 120×, and none of the 17 patients with fewer than 2,000 markers did so at 300×. For the plasma samples sequenced with 2 × 150-bp reads, the calculated values agreed with the reported LoD95 (median ratio 0.96; 45 of 47 within a factor of 1.5). The depth can therefore be chosen for each patient from the number of markers.

When mixtures of 60× from the dilution series were combined, by summing counts and expected background, the detection probability rose with the number combined (Fig. 2d). At the level labeled 6 ppm it was 0.37 for one mixture and reached 0.95 with 6 mixtures; at 12 ppm, 0.95 was reached with 2 mixtures; at 3.5 ppm, 0.95 was reached with 8 mixtures, the largest number tested. Repeatability, expressed as the coefficient of variation (CV) across replicate in-silico cell-line mixtures, improved with tumor fraction and with depth in both channels (Fig. 2e). At 60×, a CV of 20 % was reached at 15.5 ppm for cSNV and at 63.8 ppm for NMSR. In these mixtures, both detection and repeatability improved when depth was added.

### The two channels draw on different classes of somatic variation

In public pan-cancer whole genomes (PCAWG (38–40)), the numbers of SVs and of transversion SNVs per tumor varied between cancer types by more than an order of magnitude and were not proportional (Fig. 3a; Supplementary Fig. S3). Of the cancer types studied here, prostate cancer lay on the SV-rich side of the overall ratio and lung adenocarcinoma and melanoma on the SNV-rich side. The two melanoma patients of this study had acral melanoma, which carries fewer SNVs than the cutaneous melanomas that make up most of the public melanoma group.

Markers are shown for 46 of the 48 analyzed patients, those with at least one plasma sample passing the input-quality criterion (Fig. 3b,c). The NMSR marker set had a median of 293 markers per patient (122 phased pairs and 49 SV junctions). SV junctions made up a median fraction of 0.084 of the NMSR markers in lung cancer, against 0.89 in prostate cancer and 0.83 in melanoma (Fig. 3b). The median number of cSNV markers was 10,974 in lung cancer, 1,485 in prostate cancer and 827 in melanoma (Fig. 3c). NMSR markers were thus far fewer than cSNV markers, and their composition followed the cancer type.

Where both channels were positive, they gave similar levels. In the 29 plasma samples positive in both channels and sequenced with 2 × 150-bp reads, cSNV variant allele fraction (VAF) and NMSR were correlated (Pearson r of the logarithms 0.98; Spearman ρ 0.95), with a median NMSR-to-cSNV ratio of 1.02 and a Deming slope of 0.87 (Fig. 3d). The 95 % intervals of the two values overlapped in 10 of 29 plasma samples, so the two quantities are not interchangeable at the level of a single plasma sample. Over all 74 plasma samples evaluable for cSNV, 33 were positive in both channels, 5 in cSNV only, 3 in NMSR only and 33 in neither (Supplementary Fig. S4; Supplementary Table S4). Of the five peri-operative plasma samples of the two melanoma patients, one was positive in NMSR only and one in cSNV only. One of the negative plasma samples belonged to a patient whose tumor gave only 158 cSNV markers, so that its cSNV LoD95 was 0.7 %; a negative result at this limit is uninformative. Most positive plasma samples were positive in both channels, and each channel alone added a few.

In the in-silico cell-line mixtures, the LoD95 of both channels fell with molecular depth between 10× and 100× (Fig. 3e). The NMSR lines fell more steeply than the cSNV lines, for which the LoD95 at a given depth was lower with more markers (common slopes on logarithmic axes −0.93 and −0.57).

### Detection in patient plasma samples, and comparison with published analyses of the same samples

Among the 74 evaluable patient plasma samples, 38 were cSNV-positive and 41 of all 79 plasma samples were positive overall; 5 were indeterminate (Supplementary Table S4). Of the positive samples, 25 came from patients with metastatic prostate cancer (13 samples) or stage IV lung cancer (12 samples), all of whose samples were positive; of the 24 evaluable pre-operative plasma samples of the public lung cohort, 9 were positive.

Plasma samples taken around surgery were available for 15 patients with resected non-small-cell lung cancer (NSCLC) and recorded follow-up: 3 of this study and 12 of the public cohort (Fig. 4a). A recurrence was recorded in 5 of them, namely the three in-house patients (LC1, LC2 and LC3) and two public-cohort patients (LUAD-11 and LUAD-26). In LC3, ctDNA was detected before surgery and in a plasma sample drawn 5.55 months after surgery, before the recurrence recorded at 12.2 months; the plasma sample drawn after the recurrence, 27 days after the start of erlotinib, was negative, and imaging three weeks later showed a slight decrease in the size of the recurrent mass (recorded as stable disease). In LC2, the pre-operative plasma sample was negative, the plasma sample drawn within days after surgery was positive, the next plasma sample was negative, and the plasma sample drawn when the recurrence was recorded was positive in both channels. In LC1, ctDNA was detected before surgery, and none of the three post-operative plasma samples, two before and one after the recorded recurrence, was positive; the lesion recorded as recurrence improved on later imaging without anticancer treatment, and the negative plasma sample drawn after it was in keeping with this course. LUAD-11 was negative before and after surgery and recurred 36 months later; both plasma samples of LUAD-26 were below the input-quality criterion and are indeterminate. Detection in a plasma sample drawn later than the first days after surgery therefore preceded recurrence in one patient (LC3). None of the post-operative plasma samples of the 10 patients without recurrence was positive; two of these plasma samples were below the input-quality criterion. All plasma samples of the three in-house patients were sequenced with 2 × 101-bp reads, which lowers the fraction of molecules read by both mates (Methods); their per-sample LoD95 was 22.3–52.5 ppm.

The plasma samples of the public lung cohort had been analyzed by the original authors with two methods, each with an SNV and a copy-number classifier (Fig. 4b). Of the pre-operative plasma samples that passed the input-quality criterion, 8 were cSNV-positive, and every one of them was also positive by the SNV classifier of both published analyses. The published SNV classifiers were positive in further plasma samples that were cSNV-negative (5 of 24 plasma samples against the first analysis, kappa 0.59; 2 of 22 against the second, kappa 0.81). Agreement with the copy-number classifiers was lower (first analysis, 24 plasma samples: positive in both 5, in this study only 3, in the published analysis only 8 and in neither 8; kappa 0.11; second analysis, 23 plasma samples: positive in both 8, in this study only 0, in the published analysis only 7 and in neither 8; kappa 0.44). One additional pre-operative plasma sample was positive by NMSR alone. After surgery, none of the plasma samples that passed the criterion was positive in either of our channels, while the first published analysis called some of them positive (5 of 9 plasma samples; SNV classifier alone, 1 of 9) and the SNV classifier of the second called none (0 of 7). Only one of the patients with an evaluable post-operative plasma sample recurred, so these data do not allow the methods to be compared for prediction of recurrence (9 patients, none positive in our channels: 1 with and 8 without recurrence). On pre-operative plasma samples our cSNV calls were thus a subset of the published SNV calls.

In 3 in-house patients with stage IV lung cancer, serial plasma samples were positive in both channels at every draw (Fig. 4c). In LC11, both levels fell during first-line chemotherapy and were higher again in the two draws taken after radiological progression; the second and fourth plasma samples of this patient were sequenced with 2 × 101-bp reads, so their cSNV levels are not directly comparable with those of the first and third. In LC12, the two draws, the second taken at progression, gave similar levels. In LC14, the cSNV VAF rose between the first and the second draw, an interval with two recorded progressions, and was lower in the last two draws; NMSR was above the cSNV VAF at every draw (1.9 to 5.1 times); it rose 1.3-fold between the first and the second draw, against 3.4-fold for the cSNV VAF, and both channels fell by similar fractions in the last two draws. The two channels thus moved together in LC11 and LC12; in LC14 they moved in the same direction but by different amounts at the first change.

Finally, the cSNV VAF was compared with the tumor fraction published for the plasma samples of the prostate cohort (Fig. 4d). For plasma samples with tissue-informed markers, the VAF followed the published tumor fraction along the line expected for clonal heterozygous variants, VAF = tumor fraction / 2 (n = 13; Pearson r 0.93, Spearman ρ 0.91, Deming slope 0.51, median ratio 0.96). Plasma samples with markers derived from a baseline plasma sample lay along the same line, except for the plasma samples in which the original study had reported a change of the dominant clone, which lay below it (n = 24; Pearson r 0.75, Spearman ρ 0.73, Deming slope 0.48, median ratio 0.94; without those plasma samples, n = 21; Pearson r 0.95, Spearman ρ 0.95, Deming slope 0.45, median ratio 1.01). In this cohort the cSNV VAF thus followed the published tumor fraction.

### The same analysis applied to two sequencing platforms

Plasma samples of one healthy donor were sequenced on NovaSeq 6000 and on AVITI (Fig. 5a). The pooled transversion background was 9.8 ppm on NovaSeq and 4.9 ppm on AVITI (ratio 0.50); the transition classes, which are not used for calling, were higher on both platforms (28.5 and 13.9 ppm). The two plasma samples came from different blood draws of the donor, so the difference cannot be assigned to the instrument alone. The two libraries also differ in library kit (TruSeq Nano on NovaSeq, Twist cfDNA on AVITI) and in read length (2 × 101 bp on NovaSeq, 2 × 149 bp on AVITI), further reasons why the difference in background cannot be assigned to the sequencer alone. Neither plasma sample gave a false-positive result in the LoB study (Supplementary Table S1). In the plasma samples of five further healthy donors, prepared and sequenced on AVITI at another laboratory at lower depth, the pooled transversion background was 0.9–4.1 ppm (4–32 alternate molecules per plasma sample; Fig. 1c), and one of their 110 blank measurements was positive.

Plasma samples of one patient (LC13), drawn at two time points after diagnosis, the first about five years before the biopsy that supplied the markers, were sequenced on both platforms (Fig. 5b). At the second draw the cSNV channel was positive on both, and the two levels lay close to the line of identity (Illumina 773 of 114,213 molecules, 6,768 ppm; AVITI 415 of 70,299 molecules, 5,903 ppm). At the first draw neither platform gave a positive cSNV call, and the intervals of the two low values were wide and overlapping (Illumina 1 of 121,809 molecules, 8.2 ppm; AVITI 2 of 71,073 molecules, 28.1 ppm). NMSR at the second draw was also similar on the two platforms, and at the first draw supporting molecules were found in the Illumina library but not in the AVITI library (second draw, Illumina 59 of 5,547.2 molecules, 10,636 ppm; AVITI 53 of 4,105.8 molecules, 12,909 ppm; first draw, Illumina 2 of 5,629.5 molecules, 355 ppm; AVITI 0 of 3,848.7 molecules, 0 ppm). With one donor and one patient, these data show that the same analysis can be applied to libraries from both platforms; they do not establish equivalence.

In a second patient (LC3), two tubes of the pre-operative blood draw were sequenced, one on NovaSeq 6000 with 2 × 101-bp reads and one on AVITI with 2 × 150-bp reads (Fig. 5b). Both were positive in the cSNV channel, but the levels differed 2.4-fold (54 alternate molecules of 455,052 informative molecules, 118.7 ppm, against 40 of 819,626, 48.8 ppm; exact conditional p = 2 × 10⁻⁵); the difference remained on the markers evaluated in both libraries and after background subtraction. Part of it follows from read length: a base is counted only where the two mates overlap, so 2 × 101-bp reads count shorter fragments (35 % of the informative molecules were 150 bp or shorter, against 15 % with 2 × 150-bp reads), and tumor-derived molecules are short (in the AVITI library the cSNV VAF was 324 ppm in fragments of 120 bp or less and 6 ppm in fragments of 181–220 bp). When the AVITI data were restricted to the positions that two 101-base mates would both cover, the level rose from 49 to 72 ppm (95 % interval 41–117), and after adjustment for fragment length the ratio between the two libraries fell from 2.4 to 1.5 (95 % interval 1.0–2.3); the remaining difference could not be distinguished from sampling variation. Levels measured with different read lengths are therefore not directly comparable. NMSR was positive in both libraries of LC3 (4 and 1 supporting molecules; 793 and 135 ppm), with wide, overlapping intervals.

## Discussion

This study shows that circulating tumor DNA (ctDNA) can be measured in plasma by whole-genome sequencing (WGS) without manufacturing a patient-specific assay and without a panel of normals. Markers were taken from each patient’s tumor and matched-normal genomes, and three kinds of evidence were counted directly in the plasma reads: single-nucleotide variants confirmed by both mates of a read pair (cSNV), and phased variant pairs (cis-SNV) and structural-variant (SV) junctions, reported together as normalized MRD-supporting reads (NMSR; MRD, minimal residual disease). The background was measured inside each plasma sample at the positions of a shared panel, and the decision threshold and the 95 % limit of detection (LoD95) were computed for that sample. With one decision rule, 0.44 % of blank measurements were positive (most blank measurements came from one instrument type), although the background differed several-fold between plasma samples (Fig. 1d); measured levels followed the expected tumor fraction in cell-line mixtures, in the manual dilutions down to a mixing fraction of 1:1,600 (Fig. 2a), and cSNV allele fractions followed published tumor fractions in a public cohort (Fig. 4d). The aim was a measurement that calibrates itself on each sample.

Tumor-informed assays have converged on the marker classes used here. Phased variants were introduced as a low-background class in targeted sequencing (26), and a recent generation of bespoke assays selects single-nucleotide, structural and phased variants from tumor–normal WGS (41). The designs differ in where WGS stops. In a bespoke assay it is a design step: variants are selected, a patient-specific panel is synthesized, and each plasma sample is sequenced to great depth at a small number of loci (14), which gives high depth per marker. Here WGS is the measurement itself. No selection or synthesis step follows tumor sequencing, so plasma samples can be analyzed as soon as the tumor and normal genomes are sequenced, and the marker set can be derived again from the stored tumor genome. Published cohorts record patients for whom no panel could be built (18–20), in two of these cohorts because too few variants remained after selection (18, 19); here a tumor with few markers is still tested, with a higher LoD95 that is reported with the result (Fig. 2c).

Other whole-genome approaches also dispense with a bespoke panel, but several judge the plasma signal against error models derived from, or trained on, plasma samples of other individuals (21, 22). Our analysis uses no such cohort; the background rate is measured in each plasma sample. That background was higher for transitions than for every class of transversion (Fig. 1c) and highest for C>T changes at CpG dinucleotides; deamination of cytosine, which produces C>T changes, is a known source of such background (29). Only transversions were therefore used as markers. A single mixed-DNA alignment control, deeply sequenced plasma DNA pooled from several individuals, is used only to exclude artifact-prone positions and is distributed as position-level summary tables. Because the threshold is recomputed in every plasma sample from its background and its number of informative molecules, the test is designed to hold its false-positive probability at any depth; this was not tested with blank plasma samples at several depths. A threshold fixed as a number of supporting molecules would admit more false positives as depth rises, because the expected number of background molecules grows with depth; a threshold fixed as an allele fraction would gain little from added depth. Methods that estimate an error rate or a reference distribution for each sample address the same problem in other ways (35, 36). A depth chosen per patient requires a threshold derived from that sample.

Published post-operative ctDNA levels only partly define the sensitivity required, because each assay reports the levels it could detect. In one study of resected non-small-cell lung cancer, the clonal ctDNA level in patients with ctDNA detected soon after surgery who later relapsed had a median of 0.08 %, and the assay had about 95 % sensitivity at 0.008 % for samples with at least 30 ng of DNA (8); in pre-operative plasma samples of the same cohort, an assay that tracks about 1,800 variants selected from tumor and normal whole genomes detected levels below this point, down to a few ppm (11). Each assay can report only levels above its own limit of detection, so how much residual disease lies below these limits is not known. In our approach the limit is set by the number of informative molecules, that is, markers multiplied by overlap depth (Fig. 2c), and by the background measured in the same plasma sample; it falls with depth for a given marker count (Fig. 3e). That a per-sample sensitivity follows from the number of informative reads was established for patient-specific capture sequencing (13); what is added here is that the limit is the detection probability of the decision rule under the background of that plasma sample, and that it is reported with every result without entering the call. In the dilution series the cSNV LoD95 fell from 29.7 ppm at 30× to 8.1 ppm at 300× (Fig. 2b); in patient plasma samples sequenced on the Illumina platforms the median per-sample LoD95 was 79.1 ppm (range 16.7–7,100 ppm), and in those sequenced on the AVITI platform it was 17.0, 82.1 and 86.0 ppm. Depth can thus be prescribed for a patient’s marker count.

Residual disease is rarely tested once. Per-test false-positive rates accumulate over repeated tests: in a meta-analysis, the specificity of surveillance strategies that count any positive sample was lower than that of a single landmark test (42), and a serial study reported a specificity of 98.7 % per sample (7). Because our call compares a count with an expectation measured in each sample, successive samples of a patient can be combined by summing both (Fig. 2d); in the cumulative analysis of serial samples the significance level is spent over the successive samples.

The most sensitive whole-genome results reported so far rely on error-corrected library or sequencing chemistries, each validated on a single sequencing platform; one such study reported detection at tumor fractions down to 2.1 ppm in post-operative plasma samples of patients with lung cancer (27). Lowest observed fractions are not limits of detection, but they indicate a range that our analysis reaches only with many markers and high depth. The property examined here is different: the analysis places no requirement on the sequencing chemistry. Differences in error rate between instruments, kits and runs enter the test statistic through the background measured in each plasma sample, and the same analysis was applied on both platforms studied. The background of one donor’s plasma samples differed between the two (Fig. 5a), and the plasma samples of five further donors sequenced on AVITI had backgrounds below that of the NovaSeq plasma samples (Fig. 1c); false-positive blank measurements were rare on every instrument (3 of 704 on HiSeq X, 0 of 22 on HiSeq 2000, 0 of 44 on NovaSeq and 1 of 132 on AVITI; Supplementary Table S1). Because the limit of detection depends on the background of the plasma sample, a lower background is expected to lower it: when the background of the dilution mixtures of Fig. 2b (8.8 ppm) was replaced, in the calculation of the per-sample LoD95, by that measured in the six healthy-donor plasma samples sequenced on AVITI (3.0 ppm), the calculated LoD95 was 12 ppm at 60× and 7.9 ppm at 120× molecular depth, against 18 and 12 ppm measured with the original background; these are calculated values, not measurements. In one patient sequenced on both, the levels were close to the line of identity at a draw with a high level and had wide, overlapping intervals at a draw with a low level (Fig. 5b). In a second patient, whose Illumina library had shorter reads, the cSNV level was lower on AVITI, and read length accounted for part of the difference (Fig. 5b).

Because the analysis takes its background from each plasma sample and does not depend on a particular instrument, reagent kit or reference cohort, it can be delivered as software. The software (MRDid) runs as a container on an institutional server or as a cloud service on AWS, so that sequencing data, not samples, are sent for analysis. Large language models such as Claude (43), ChatGPT (44) and Gemini (45) have advanced rapidly, and agents built on them are likely to be used increasingly in medicine (46). A cloud service of this kind can be offered through an application programming interface, and such an agent could then call it as a tool, requesting an analysis and retrieving its report. Because the only local requirement is a sequencer that produces standard WGS libraries, the analysis could also be used in countries where no provider of MRD testing operates, without sending samples abroad.

The study has limitations. The design is tumor-informed and requires tumor tissue and a matched normal. Tumors with few somatic variants have high limits of detection, and phased and junction markers were far fewer than cSNV markers in most patients (Fig. 3b,c). Only fragments read by both mates are counted, so read length limits the usable depth: in the in-house plasma samples sequenced with 2 × 101-bp reads (Fig. 4a) the overlapping fraction was 0.19 against 0.57 at 2 × 150 bp, and reads of at least 2 × 150 bp are recommended. The cohort is small and the public cohorts were analyzed retrospectively, so detection could not be related prospectively to outcome. Specificity was estimated only in plasma samples of healthy donors. Tumor or matched-normal sequencing of 3 patients did not meet the input-quality criterion and these patients were excluded, and 4 because processing of their tumor sequencing data was not complete at the data cutoff. The background at the marker positions differed between marker sets (Supplementary Table S1c). The blank panel consists of common polymorphic positions, so DNA of another person raises the measured background, and a recent transfusion or a transplant would invalidate the measurement. Analytical values apply to the instruments and library kits studied.

In summary, a standard plasma WGS library, analyzed against the patient’s own tumor and normal genomes and calibrated on the plasma sample itself, gave a ctDNA measurement with a nominal false-positive probability and a detection limit for each sample. Its sensitivity is set by marker count and depth; the first is known once the tumor is sequenced, and the second can be chosen. Prospective studies are needed to establish what this adds to clinical decisions.

## Methods

### Cohorts and datasets

#### Design

We analyzed whole-genome sequencing (WGS) data of tumor tissue, matched normal leukocytes and plasma cell-free DNA (cfDNA) from four cohorts that differ in institution, library chemistry and sequencing platform (Table M1). The method estimates its error background inside each plasma sample, so protocol diversity is a test of the approach rather than a confound. Cohort, kit, extraction method, instrument and laboratory covary; differences in background between cohorts are therefore reported as differences between protocol bundles and not as effects of a single factor.

#### Inclusion and exclusion

A patient was included only if a tumor alignment, a matched-normal (leukocyte or buffy-coat) alignment and at least one plasma alignment were available. Patients lacking one of the three were not analyzed against a substitute normal, because germline variants in the marker set would inflate both the signal and the false-positive rate. Of 85 patients cataloged, 48 were analyzed and 37 were not (Supplementary Table S5 gives the reason for each; Supplementary Fig. S5). Most exclusions were for tumor or matched-normal sequencing data that the original authors did not release or deposit. The sample-identity check described below excluded 2 patients. In the public lung cohort, 3 patients were excluded because the tumor or matched-normal sequencing data did not meet the input-quality criterion (fraction of bases with quality ≥ 30 below 75 %). In the public prostate cohort, 4 patients were not analyzed because processing of their tumor sequencing data was not complete at the data cutoff.

#### In-house cohorts

Plasma samples and matched buffy coat were collected at Inha University Hospital. Two cohorts contributed: non-small-cell lung cancer (NSCLC; 7 patients, 24 plasma samples; patients with resected early-stage disease sampled before and after surgery, and patients with stage IV disease sampled before or during systemic treatment) and melanoma (2 patients, 5 plasma samples). Tumor DNA of all in-house lung cancer patients came from formalin-fixed paraffin-embedded (FFPE) blocks of the surgical or biopsy specimen. Tumor DNA of the two melanoma patients came from FFPE tissue. Plasma samples of in-house healthy donors were used as tumor-free blank material (see Limit of blank).

#### Public datasets

Two published plasma WGS datasets were re-analyzed from the deposited reads: (i) patients with NSCLC, with tumor, matched-normal and plasma sequencing, and healthy-donor plasma samples of the same study (Zviran et al. 2020 (21); European Genome-phenome Archive EGAD00001006237); (ii) deep plasma WGS of metastatic castration-resistant prostate cancer with metastatic tissue biopsies (Herberts et al. 2022 (47); EGAD00001008460). Of the 28 analyzed patients of the lung cohort (histology from the supplementary tables of the original publication (21)), 17 had adenocarcinoma, 8 squamous cell carcinoma and 3 another histology. Two public tumor–normal pairs (the melanoma cell line COLO829 (48) and the pancreatic cancer cell line HG008 (49)) served only as additional marker sets for the limit of blank, as did one in-house melanoma tumor with its matched normal for which no plasma sample was analyzed (MEL-C), and one further public healthy-donor plasma sample (IH01; Snyder et al. 2016 (32)) as a blank. All public datasets are listed in Supplementary Table S6.

#### Clinical outcome of the public lung cohort

Recurrence and follow-up were taken from the follow-up publication of the same cohort (Widman et al. 2024 (22)). Neither publication gives a key between its patient labels and the deposited samples; patients were matched by stage, sex and sampling time points. Where recurrence status differed between the two publications, the later record was used.

**Table M1.**
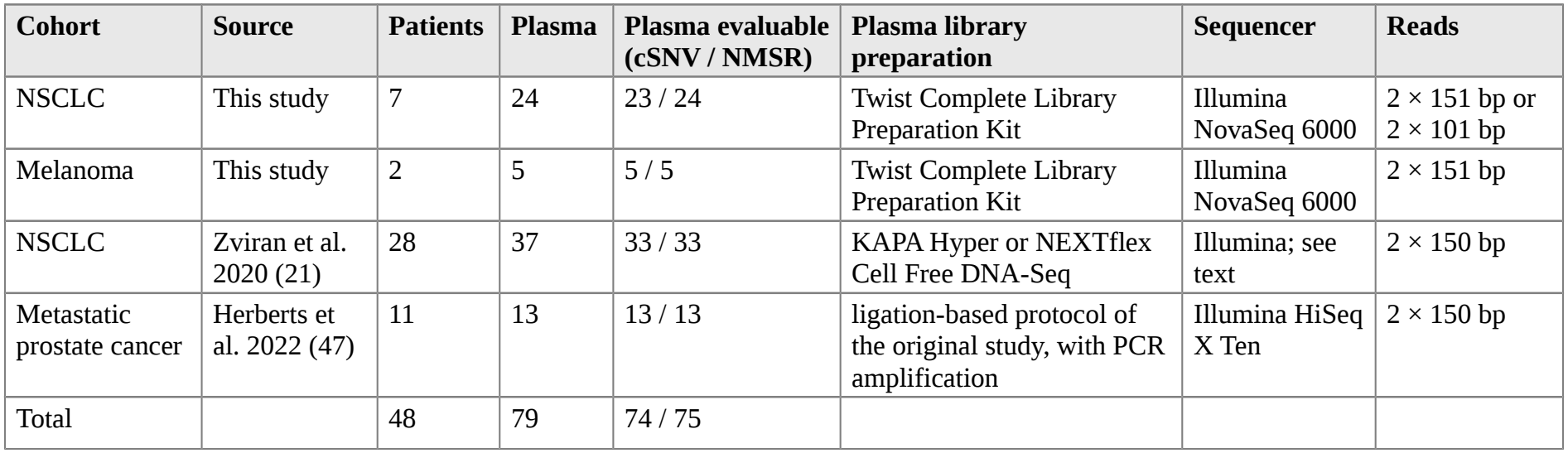
Cohorts, library preparation and sequencing. Patients are those analyzed; plasma samples are distinct plasma specimens. Kits and instruments of the public cohorts are as stated in the original publications. Per-library values are in Supplementary Tables S5, S7 and S8.

| **Cohort** | **Source** | **Patients** | **Plasma** | **Plasma evaluable (cSNV / NMSR)** | **Plasma library preparation** | **Sequencer** | **Reads** |
|---|---|---|---|---|---|---|---|
| NSCLC | This study | 7 | 24 | 23 / 24 | Twist Complete Library Preparation Kit | Illumina NovaSeq 6000 | 2 × 151 bp or 2 × 101 bp |
| Melanoma | This study | 2 | 5 | 5 / 5 | Twist Complete Library Preparation Kit | Illumina NovaSeq 6000 | 2 × 151 bp |
| NSCLC | Zviran et al. 2020 (21) | 28 | 37 | 33 / 33 | KAPA Hyper or NEXTflex Cell Free DNA-Seq | Illumina; see text | 2 × 150 bp |
| Metastatic prostate cancer | Herberts et al. 2022 (47) | 11 | 13 | 13 / 13 | ligation-based protocol of the original study, with PCR amplification | Illumina HiSeq X Ten | 2 × 150 bp |
| Total |  | 48 | 79 | 74 / 75 |  |  |  |

The original publication of the public lung cohort states that sequencing was done on Illumina HiSeq X. The read headers of the deposited files indicate that part of the tumor and matched-normal libraries, and a few plasma libraries, were produced on other Illumina instruments (NovaSeq 6000 series and HiSeq 4000 series); the instrument inferred for each library is given in Supplementary Tables S5, S7 and S8.

The plasma input-quality criterion was failed by 4 plasma samples, which are indeterminate for both channels; 1 plasma sample failed the contamination check, so that its consensus single-nucleotide-variant (cSNV) result was withheld (both described under Quality control).

### Sample processing and sequencing (in-house samples)

In-house samples were sequenced on Illumina NovaSeq 6000 instruments (2 × 151 or 2 × 101 bases) at two sequencing providers, except the tumor of LC14 (NovaSeq X, 2 × 143 bases); some of the plasma samples were sequenced on Element AVITI instruments (2 × 150 cycles). Libraries were prepared with the TruSeq Nano DNA kit (Illumina) or with library preparation kits of Twist Bioscience, depending on the provider and the sample type. FFPE tumor DNA of the first patients was processed as described previously (50). The provider, the library kit and the read configuration of every library are listed in Supplementary Tables S5 and S7–S9, and the procedures are described in Supplementary Methods. Where the records of an order do not name the kit, the method that the same provider described for the same sample type is given (Supplementary Methods).

Of the in-house plasma samples, 14 (all from the lung cohort) were sequenced with 2 × 101-bp reads and the others with 2 × 151-bp reads. The method counts only cfDNA molecules whose two mates both cover a marker position, so the usable depth depends on the fraction of read pairs that overlap. In the patient plasma samples evaluable for cSNV, the median fraction of molecules covered by both mates at the marker positions was 0.19 with 2 × 101-bp reads and 0.57 with 2 × 150-bp or 2 × 151-bp reads; paired-end reads of at least 150 bp are therefore recommended. The 2 × 101-bp plasma samples are reported as measured, with their own, higher limits of detection. Throughout, limits of detection are stated per number of informative molecules, that is, molecules read by both mates at the marker positions; "molecular depth" denotes the number of distinct molecules covering a position after removal of duplicates, the two mates of a read pair counting as one molecule.

### Alignment and variant calling

Reads were trimmed with fastp v0.22.0 (51), aligned to GRCh38 (52) with bwa-mem2 v2.3 (53), duplicate-marked with samblaster v0.1.26 (54) and sorted with samtools v1.23.1 (55). Coverage was summarized with mosdepth v0.3.14 (56).

Somatic single-nucleotide variants (SNVs) were called from each tumor–normal pair with Strelka2 v2.9.2 (57) and MuSE v2.0 (58); only variants passing the filters of both callers were kept (consensus set). Requiring two independent callers is the first guard against artifacts of FFPE tumor DNA. Germline variants were called from the matched normal with Strelka2 in germline mode. Somatic structural variants (SVs) were called with Delly v2.1.0 (59), and the junctions were resolved to base level with JuLI (60); junctions passing Delly’s filters and found by both tools were kept as candidates.

### Patient-specific marker definition

Three kinds of marker were defined for each patient. No patient-specific reagent is made at any step.

#### Alignment control

The method uses no panel of normals. Artifact filtering relies on the patient’s matched normal and on a single mixed-DNA alignment control: plasma DNA pooled from several individuals, sequenced deeply and aligned with the same pipeline. The control is not used as sequencing reads. It is distributed with the software as position-level summary tables derived once from its alignment: for every genomic position the number of distinct molecules and the number carrying each non-reference base, the pairs of nearby non-reference bases found on one fragment, and the positions at which clipped alignments end. The analysis reads these tables, and the same tables are used for every patient, kit and platform. Their purpose is to mark positions at which short cfDNA fragments align wrongly or ambiguously (for example in paralogous sequence) and clipped alignments that mimic an SV junction; the background rate of a plasma sample is never taken from the control.

#### Consensus SNV (cSNV) markers

Only transversions of the consensus set are used (see Choice of marker classes). For each plasma sample, a transversion is evaluated as a marker if it passes the following filters. (i) Control filter: the alternate allele must be absent or nearly absent in the matched normal and the alignment control (counts summed), which removes residual germline variants, clonal hematopoiesis and recurrent site artifacts. (ii) Filters measured in the plasma sample itself at the marker position: positions at which many covering molecules carry insertions, deletions or clipped bases, at which the alternate-supporting reads carry additional mismatches, or at which reads of low mapping quality are found, are excluded. (iii) Sequence context: markers in or next to homopolymer runs are excluded. (iv) Markers inside the immunoglobulin and T-cell-receptor loci are excluded, because rearrangement of these loci in the leukocytes of the matched normal can let germline polymorphisms pass as somatic variants. (v) Markers that coincide with a common germline polymorphism (dbSNP (61) common variants, minor-allele frequency ≥ 5 %) are excluded. Excluded markers contribute neither to the count of supporting molecules nor to the depth. For cell-line material without a matched normal (see Analytical validation), filter (v) was not applied.

#### Phased SNV pairs (cis-SNV)

Pairs of consensus somatic SNVs that lie within one read length of each other were tested in the tumor alignment, and pairs found repeatedly on the same read, without discordant reads and without strand, read-position, mismatch or clipping bias, were kept. Pairs in which either variant coincides with a common germline polymorphism were removed. For each plasma sample, a pair was not evaluated if any fragment of the controls (matched normal and alignment control, counts summed) carried both variants, or if more than a few control fragments carried one of them.

#### SV junctions

Candidate junctions were filtered in five steps: both breakpoints on the primary chromosomes; no record of a population SV database (gnomAD-SV, sites file of release v4.1 (62, 63)) near both breakpoints; no anomalous local depth at either breakpoint in the matched normal; no junction-supporting read in the matched normal; and neither breakpoint in low-complexity, tandem-repeat or satellite sequence or in an immune-receptor locus. For each plasma sample, a junction was additionally dropped if the alignment control showed clipped reads ending at either breakpoint.

#### Plasma-informed marker sets (comparison with published tumor fraction only)

For patients of the prostate cohort with serial plasma samples but no tumor tissue, cSNV markers were derived with the same pipeline from the baseline plasma sample, which had a high published tumor fraction, in place of tumor tissue, with the matched leukocytes as normal. Because a plasma library contributes many artifactual calls of low allele fraction, the marker set was restricted to variants whose baseline allele fraction lay in a fixed band around the fraction expected for a clonal heterozygous variant (half the published tumor fraction of the baseline plasma sample). The published value is used only to select markers. These patients are not part of the cohort of Table M1; they appear only in Fig. 4d, and the baseline plasma sample itself was not re-measured.

### Detection in plasma

#### Counting (Fig. 1b)

At each marker position, a cfDNA molecule is informative if both mates of the read pair cover the position and neither mate has an insertion, deletion or clipped base. An informative molecule supports the variant only if both mates carry the alternate allele. Duplicate-flagged reads are excluded. For a plasma sample, k is the number of supporting molecules summed over the evaluated markers and D the number of informative molecules summed over the same markers; the raw cSNV variant allele fraction (VAF) is k / D.

#### In-sample blank

The background is measured in the same plasma alignment, not taken from a reference cohort. A fixed panel of about 0.94 million positions of common single-nucleotide polymorphisms (dbSNP, minor-allele frequency ≥ 5 %), chosen to cover all trinucleotide substitution classes, is counted once per plasma sample with the same rule as the markers. Panel positions covered by any record of the individual’s germline call set, the marker positions themselves, and positions with the alternate allele in the controls are removed, as are positions failing the read-level filters applied to markers. The remaining positions are homozygous reference in the individual, so an alternate molecule there is an error. Panel positions are then allotted to the evaluated markers: each marker draws positions of its own trinucleotide substitution class, in order of similarity in local depth and mappability, and no position is used twice. With the marker numbers of a tumor genome the eligible positions of every class present among the markers are used up, so that in practice the blank comprises the eligible transversion positions of the panel. The background rate is expressed as a point estimate, r_point = k_blank / D_blank (pooled alternate and informative molecules of the allotted positions), and as its one-sided 95 % Poisson upper bound, r_ucb.

#### Matched background at the marker positions

In blank measurements (marker sets applied to tumor-free plasma samples of other individuals) the rate of alternate molecules at marker positions was not the same for all markers: markers with a low VAF in the tumor, which include more artifactual calls, carried more background than the panel rate predicts, and markers with a high tumor VAF less. Markers are therefore grouped into three classes of tumor VAF, and the informative depth of each class, D_c, is multiplied by a fixed class factor f_c, giving the expected background r × Σ f_c D_c. The factors are constants of the software, estimated once by Poisson maximum likelihood from the blank measurements of 36 healthy-donor plasma samples of this study: 1.52 for markers with a tumor VAF below 0.2, 0.84 for 0.2 to below 0.3, and 0.76 for 0.3 or more (Supplementary Fig. S1). Supplementary Fig. S2 shows the same comparison for single measurements against the Poisson range of the expected count. Five further healthy-donor plasma samples were analyzed after the factors had been fixed, and their blank measurements were judged with the fixed factors (Limit of blank, below). In addition, because the factors were estimated from blank measurements that also enter the reported false-positive rate, the factors were estimated again in three ways and the held-out measurements were judged with them: from the 33 public plasma samples alone, with the measurements of the 8 in-house plasma samples (NovaSeq 6000 and AVITI) held out; and from the blank measurements of all 41 plasma samples, the five shallow AVITI samples included, without one marker set (22 folds) or without one blank plasma sample (41 folds), and the held-out runs were judged again with the unchanged decision rule. The re-estimated factors differed from the values estimated on all of these measurements by at most 12 % (marker sets), 5.6 % (plasma samples) and 6.3 % (public plasma samples alone). With the factors estimated from the public plasma samples alone, 1 of the 176 held-out measurements of the in-house plasma samples was positive.

#### Per-sample decision

The test asks whether the supporting molecules of a plasma sample exceed what its own background explains. The null expectation is set conservatively: it is the 95 % upper bound of the expected background, which carries the uncertainty of the measured blank rate and of the class factors and is never lower than r_ucb × Σ f_c D_c. The test statistic is stratum-weighted. Tumor-derived molecules fall on markers of high tumor VAF more often than background molecules do, so each marker with at least one supporting molecule contributes a weight that depends on its tumor-VAF class (the logarithm of the ratio of expected signal plus background to expected background in that class, computed from the class factors and the mean tumor VAF of the classes in the sample; no patient-specific constant is fitted). A marker contributes at most once. The weighted sum is compared with its exact null distribution, with Poisson counts per class. A plasma sample is cSNV-positive when the resulting probability is below 0.01 and at least two supporting molecules were observed in total. The significance level of 0.01 per sample follows the recommendation of the consensus protocol for analytical validation of tumor-informed assays (64; protocol document, section 2.4.1). When tumor VAF is unavailable for more than a small share of the markers, the test reduces to the unweighted form, P(Poisson(r_ucb × D) ≥ k) < 0.01 with k ≥ 2. The background-subtracted VAF is max(0, k − r_point × Σ f_c D_c) / D.

#### Fragment-end artifact

Some plasma libraries carry, at repeat-element positions, molecules in which a base close to a fragment end differs from the reference in the same way on both mates, and the marker sets of some fixed-tissue tumors contain many low-VAF markers at such positions; together these give alternate molecules at marker positions well above the blank-panel background. The software tests each plasma sample for this pattern in its own blank panel (alternate molecules close to fragment ends at repeat-element positions against other positions) and each marker set for its share of low-VAF markers in repeat elements. When either test is met, molecules in which the position lies close to a fragment end are not counted at repeat-element positions, at the marker positions and at the blank positions alike, and a second set of class factors, estimated in the same way from blank measurements judged with this exclusion, is used (0.77, 0.83 and 0.74 for the three classes). In this study the marker-set test was met by the marker sets of three patients (LC1–LC3), and the exclusion applied to all measurements made with these sets, in patient plasma samples and in blank plasma samples; the library test was met by six other plasma libraries, to which it also applied. All other measurements were computed without it (Supplementary Tables S1, S4 and S8).

#### Per-sample limit of detection

Because the threshold depends on the number of markers, the depth and the sample’s own background, the limit of detection is specific to each plasma sample and is reported with every result. The per-sample 95 % limit of detection (LoD95) is the tumor-derived VAF, in parts per million (ppm) of the informative molecules, at which the decision rule above gives a positive result with probability 0.95 (65). It is computed with the decision threshold derived from the upper bound of the background, with the background actually expected taken at its point estimate, and with the tumor signal distributed over the markers in proportion to their tumor VAF. A per-sample sensitivity derived from the number of informative reads alone, the product of the number of mutations analyzed and the unique depth, was introduced earlier for patient-specific capture sequencing (13). The value reported here differs in three respects. It is the detection probability of a stated decision rule, following the definition of a limit of detection for measurement procedures, and not the reciprocal of the number of informative reads. It contains the background of the same plasma sample, so two plasma samples with the same number of informative molecules but different backgrounds have different LoD95. And it is descriptive: a result is called positive or negative by the decision rule alone, and no result is classified by its LoD95. A negative result does not exclude ctDNA below the LoD95.

#### NMSR channel

Normalized MRD-supporting reads (NMSR; MRD, minimal residual disease) summarize the two kinds of marker that require coincident evidence in one molecule. For a phased pair, a fragment is informative if its two mates, after exclusion of duplicates, of reads with insertions, deletions or clipping and of reads with several additional mismatches, cover both positions with both mates, or one position with both mates and the other with one; it is supporting if every covering read carries the alternate allele at the positions it covers. For a junction, a supporting molecule is a read pair with a split read that matches the junction sequence with high mapping quality. With S_cis and S_sv the supporting molecules, D_span the informative fragments summed over the evaluated pairs, M_sv the number of evaluated junctions and d the mean fragment depth at the cSNV marker positions,

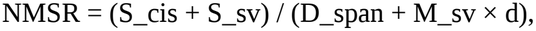

that is, supporting reads divided by markers × depth, expressed in ppm. A molecule supporting two neighboring markers is counted once. The junction term of the denominator is approximate, because the depth at each junction is not measured and a junction in an amplified segment yields more supporting molecules than a diploid marker; NMSR is therefore less exact as a quantity for tumors whose junctions lie in amplified regions. No supporting molecule was observed in any blank measurement (0 of 902); a plasma sample is therefore NMSR-positive with one or more supporting molecules. The corresponding LoD95 is the NMSR level at which three supporting molecules are expected, LoD95 = 2.996 × 10⁶ / (D_span + M_sv × d) ppm, where 2.996 = −ln 0.05.

#### Overall call

A plasma sample is positive if the cSNV channel or the NMSR channel is positive. It is negative only if the cSNV channel was evaluated and negative and the NMSR channel was valid and negative; NMSR alone never gives a negative result, because the NMSR markers are few in most patients, so that the absence of supporting molecules does not exclude tumor DNA. In all other cases the result is indeterminate.

#### Quality control and its consequences

One input-quality criterion applies to tumor, matched normal and plasma alike. On aligned reads sampled from fixed genomic windows, the fraction of bases with quality ≥ 30 (Q30) must be at least 75 % and the modal read length at least 100 bp; a Q30 below 85 % or a read length below 150 bp gives a warning only. In addition, the genome-wide mean read depth must be at least 5×, a floor that separates whole-genome data from targeted data and is not a quality grade. A tumor or matched normal that fails stops marker definition, so that the patient cannot be analyzed. A plasma sample that fails is reported as indeterminate, and the patient’s other plasma samples are unaffected.

Sample identity is tested at 1,000 positions, sampled across the autosomes, at which the matched normal is homozygous for the non-reference allele, using reads with a mapping quality of at least 60: the fraction of these positions that are also homozygous non-reference in the tumor, or in the plasma sample, must be at least 0.95 (0.90–0.95 gives a warning). A tumor that fails is not used; a plasma sample that fails is not analyzed and is reported as indeterminate.

Plasma contamination by DNA of another individual is estimated from the blank panel. At positions where the patient is homozygous reference, foreign DNA produces alternate molecules at a rate that rises linearly with the population allele frequency of the alternate allele, with a slope equal to the foreign fraction, whereas sequencing errors do not depend on allele frequency. The unfiltered alternate rate at uniquely mapping panel positions (allele frequency 0.05–0.5; positions that look heterozygous removed) is regressed on allele frequency, weighted by depth. An estimate below 0.3 % passes, 0.3–1 % gives a warning, and 1 % or more fails. When the check fails or could not be run, the cSNV result is withheld, because foreign DNA inflates the in-sample background; the NMSR channel, which foreign DNA does not affect, is still evaluated, so that such a plasma sample can be positive through NMSR but is otherwise indeterminate and never negative. The check needs no additional sequencing.

A result is thus indeterminate when the plasma sample fails the input-quality or identity check, when a check could not be run, or when the cSNV channel is withheld or not evaluable (no marker with informative depth, or no estimable background) and NMSR is not positive.

#### Cumulative analysis of serial samples

For serial plasma samples of one patient judged with the same marker set, the evidence is also summed over the segment of consecutive samples since the last individually positive sample: supporting molecules, informative molecules and expected background are added and tested with the rule above, and NMSR supporting molecules and denominators are added likewise. To keep repeated testing from inflating false positives, the significance level is spent over successive samples: at the j-th cSNV-evaluable sample of a segment (j ≥ 2) the cumulative test uses the level 0.01 / ((j − 1) j), which sums to 0.01, so that within a segment the cumulative cSNV rule adds at most 1 % false positives over any number of samples. A sample without a cSNV result is skipped in the cSNV sum, and individual calls are never changed.

#### Software version

The analysis software is version 1.0.2. The software runs as a container, without network access during the analysis, on an institutional server or in a cloud environment. The analyses of this study were run on an institutional server. Analyses were performed in R v4.0.0 (66).

#### Cloud service

MRDid is also offered as a cloud service hosted on Amazon Web Services (https://mrdid.inha.com; access after registration and approval). A user creates a patient record and uploads the paired FASTQ files of the tumor and of the matched normal; the service aligns them and derives the marker sets, and reports the mean depths and the numbers of cSNV, cis-SNV and SV markers for the user to confirm. Each plasma sample is then added with its collection date and its paired FASTQ files; the service analyzes it against the stored markers and returns the result of each channel with downloadable output files, and the results of successive plasma samples are shown on one time axis together with the date of surgery. Files are uploaded from the browser as gzip-compressed FASTQ, without additional tools, and kept in object storage. The service is deployed on a managed Kubernetes cluster and consists of two pipelines, pre-processing of the tumor–normal pair and analysis of a plasma sample; the second can be started only after the first has completed for that patient. The cluster adds nodes when analyses are queued, so that several users can run analyses at the same time, and removes nodes that have been idle for a set time.

### Choice of marker classes

Only transversions are used as cSNV markers because transitions carry a higher background in cfDNA, dominated by C>T at CpG dinucleotides. On the blank panel of the 41 healthy-donor plasma samples, the pooled background was 6.5, 8.6, 15.5 and 14.7 ppm for T>G, C>G, T>A and C>A, against 25.2 ppm for C>T outside CpG, 35.4 ppm for T>C and 62.4 ppm for C>T at CpG (Fig. 1c). Phased pairs and SV junctions were chosen as the second channel because each requires two independent events in one molecule and therefore has a background close to zero; the two channels rest on different kinds of evidence (Fig. 3).

### Analytical validation

The design followed the generic protocols for analytical validation of tumor-informed circulating tumor DNA (ctDNA) assays (64).

#### Limit of blank (LoB; Fig. 1d)

A blank measurement applies the marker set of one individual to a tumor-free plasma sample of another individual, with the complete procedure and decision rule (65). The 41 blank plasma samples came from healthy donors (one in-house donor contributed a plasma sample on each of the two platforms): 32 of the public lung study, 2 in-house donors sequenced on NovaSeq 6000, 6 in-house donors sequenced on Element AVITI (67) and the public donor IH01 (32) (HiSeq 2000, 2 × 101 bp) (Supplementary Table S9). The five additional healthy-donor plasma samples sequenced on Element AVITI are shallow (molecular depth 13.9–19.2×; Supplementary Table S9). They were analyzed after the class factors of the matched background had been fixed and were not used to estimate them; 1 of the 110 measurements with these plasma samples was positive in the cSNV channel (one-sided exact 95 % upper bound 4.2 %). The plasma contamination or input-quality checks excluded 6 further healthy-donor plasma samples. Each blank plasma sample was tested against 22 marker sets (11 prostate, 6 lung and 3 melanoma of the patient cohorts, and the two public cell-line pairs), giving 902 blank measurements (Supplementary Table S1). For donors without a matched-normal genome, markers coinciding with the donor’s own germline calls, made from the plasma sample, and positions at which the blank plasma sample itself showed a germline-like alternate fraction were removed. The false-positive rate is the fraction of positive blank measurements, with a one-sided exact binomial 95 % upper bound: 4 of 902 for cSNV (0.44 %; upper bound 1.0 %) and 0 of 902 for NMSR (upper bound 0.33 %). The bounds treat the measurements as independent, although the measurements share plasma samples and marker sets. Plasma samples of cancer patients were not counted in the blank study. As an additional check after the class factors had been fixed, 3 plasma samples of patients of the public lung cohort were tested against the marker sets of other individuals (0 of 66 measurements positive).

#### Dilution series (Fig. 2b)

The pre-operative plasma sample of one patient of the public lung cohort (donor; LUAD-05, 24,766 evaluated markers) was diluted in silico into a pool of 13 tumor-free plasma samples of the same study, all of which pass the input-quality criterion. Read pairs of donor and pool were sampled to molecular depths of 30×, 60×, 120×, 180× and 300× at nominal donor-derived allele fractions of 5–100 ppm (30×), 3–50 ppm (60×, 120×, 180×) and 2–10 ppm (300×), with 31–60 independent mixtures per level (872 mixtures in total: 155 at 30×, 271 at 60×, 155 at 120×, 155 at 180× and 136 at 300×). One pool was used at all depths so that the background composition is the same; at 300× a mixture samples most of the pool, so replicates share recipient molecules and the estimate at this depth is less well supported. Each mixture was judged like a patient plasma sample, against the blank panel measured in the same mixture. The x-axis is the expected tumor fraction: the fraction of donor molecules in the mixture multiplied by the donor’s cSNV VAF, measured with the same marker rules and controls as the mixtures. The LoD95 at each depth was estimated by probit regression of detection on log10 expected tumor fraction with a slope common to the five depths, with confidence intervals by the delta method: 29.7 ppm (95 % CI 23.9–36.9) at 30×, 18.2 (15.3–21.8) at 60×, 12.2 (10.0–15.0) at 120×, 9.2 (7.5–11.3) at 180× and 8.1 (6.7–9.8) at 300× (Supplementary Table S3). For Fig. 2d, mixtures of 60× of the same level (60 per level) were combined by summing counts and expected background and judged at the single-sample level of 0.01, without spending of the significance level; intervals are exact binomial for single mixtures and the 2.5th to 97.5th percentiles of a bootstrap over mixtures for combinations. For the calculated LoD95 with the background of AVITI plasma samples (Discussion), the per-sample LoD95 of 12 mixtures per depth was recomputed with the released function after the blank-panel rate of each mixture had been replaced by the rate pooled over the six healthy-donor plasma samples sequenced on AVITI, all other inputs unchanged; the ratio of the recomputed to the original value was applied to the LoD95 estimated by probit regression.

#### Cell-line experiments (Fig. 2a, 2e, 3e)

Five cancer cell lines (A375SM, WM-266-4, HCC-95, HCC-1954 and SNU-16), obtained from the Korean Cell Line Bank (Seoul, Republic of Korea), were used in two designs; NA12878 DNA was obtained from the Coriell Institute for Medical Research (Camden, NJ, USA). In the manual series, an equal-mass pool of DNA of the five lines was diluted into NA12878 DNA (68) over eight two-fold steps, so that each individual cell line was present at 1:100 to 1:12,800 by mass (all five lines together, 1:20 to 1:2,560); the mixed DNA was sheared to a target of 150–200 bp (observed median 125–133 bp), and three separate dilution series were prepared and sequenced (these sequencing data were first presented in a meeting abstract (31)); each line was evaluated separately in each mixture (120 measurements per channel; Supplementary Table S2). In the in-silico series, reads of each line, sequenced after fragmentation to cfDNA-like lengths, were sampled to molecular depths of 10–100× over a range of tumor fractions and marker numbers; these data contain tumor reads only, so the cSNV background was added as Poisson counts at the rate measured in the blank plasma samples, and NMSR carried no background. The cell lines have no matched normal, so their germline variants act as markers of the line and the common-polymorphism filter was not applied; in the manual mixtures, panel positions that are non-reference in NA12878 or in any of the lines were removed from the blank. The expected tumor fraction is the mixing fraction multiplied by the VAF of the markers in the pure line. Quantification was assessed by Pearson correlation and Deming regression of the logarithms of measured against expected values (Fig. 2a). For Fig. 3e, the LoD95 of each combination of depth and marker number was obtained by probit regression across dilution levels (interpolation between the bracketing levels where detection was completely separated), and its dependence on depth by linear regression of log10 LoD95 on log10 depth, with a slope common to the conditions of a channel (NMSR, one condition per cell-line marker set; cSNV, fixed numbers of 5,000, 10,000, 20,000 and 50,000 transversion markers, median over cell lines).

#### Precision (Fig. 2e)

Repeatability was expressed as the coefficient of variation (CV; standard deviation divided by mean) of the measured, background-subtracted tumor fraction across replicate in-silico mixtures of the same line, depth and level; zeros and negative values were included. CVs were pooled over the five lines as the root mean square of the within-line CVs, with bootstrap 95 % intervals from resampling replicates within lines. Depths above 60× were obtained by merging disjoint replicate runs of the 60× series.

#### Per-sample LoD95 (Fig. 2c)

The per-sample LoD95 of each evaluable patient plasma sample is shown against its informative molecules D; one plasma sample lies outside the axis range and is not drawn. The reference line is the LoD95 expected for the median background of the cohort, and the band that for the 10th to 90th percentile of the background; both are drawn lighter beyond the largest number of informative molecules observed. The two horizontal reference lines are the median per-sample LoD95 of two tumor-informed assays (4.0 and 1.2 ppm, as VAF), calculated here from the per-sample values in the supplementary table of that study (69; 331 and 299 plasma samples).

#### Calculated LoD95 and depth for each patient (Fig. 2f, g)

For each analyzed patient, the cSNV LoD95 was calculated with the LoD95 function of the analysis software (significance level 0.01, at least two supporting molecules) for informative molecules D = evaluated markers × molecular depth × 0.574, the median overlap fraction of the 2 × 150-bp plasma libraries of this study (range 0.43– 0.79). One background was used for all patients, the cohort median used for the reference curve of Fig. 2c; the 10th and 90th percentiles of the cohort background were used as sensitivity analysis. The classes of tumor VAF were not weighted in this calculation. The depth needed for a target was the smallest depth from which the LoD95 stayed at or below the target (10–1,000×). The calculation was compared with the LoD95 reported for each plasma sample (Supplementary Table S4); it does not model the lower overlap of 2 × 101-bp libraries.

#### Platform comparison (Fig. 5)

Plasma samples of one healthy donor were sequenced on Illumina NovaSeq 6000 and on Element AVITI (the two libraries are from different blood draws of the donor and were made with different library kits and read lengths, TruSeq Nano and 2 × 101 bp for NovaSeq and Twist cfDNA and 2 × 149 bp for AVITI, so the background cannot be assigned to the sequencer alone), and the blank-panel background was compared for transitions and for transversions (exact Poisson confidence intervals; ratio of rates by the exact conditional test). Plasma samples of one patient drawn at two time points, and a second tube of the pre-operative draw of another patient, were sequenced on both platforms (3 additional libraries) and the two channels were compared between platforms.

#### Fragment length and read length

For the two libraries of the pre-operative plasma sample of LC3, every molecule counted at the marker positions was collected with the counting rules of the analysis, together with its fragment length (the template length of the read pair), and the VAF was computed by fragment-length bin. To emulate 2 × 101-bp reads in the 2 × 150-bp library, a molecule was kept only if the marker position lay in the overlap that two 101-base mates of that fragment would have. The ratio of the two libraries was estimated by the exact conditional test of two Poisson rates and, adjusted for fragment length, by Poisson regression with the fragment-length bin as a factor.

#### Plasma samples around surgery (Fig. 4a)

Patients with resected non-small-cell lung cancer and recorded follow-up are shown, those with recurrence first, ordered by time to recurrence, then those without, by length of follow-up. The pre-operative and the post-operative result of a patient is shown as detected when any plasma sample of that period was positive. The plasma samples of the public cohort, for which the day of the draw was not available, are placed at nominal positions before and after surgery. Recurrence, imaging assessments and treatment after recurrence of the in-house patients were taken from the clinical records.

#### Comparison with published analyses of the public lung cohort (Fig. 4b)

The plasma samples of this cohort were analyzed by the original authors with two methods, each with an SNV and a copy-number classifier (Zviran et al. 2020 (21); Widman et al. 2024 (22)). Published z-scores were taken from the supplementary tables of the two publications and called with the thresholds stated there (SNV z > 3 and copy number z > 0.9 for the first; 1.818 and 1.902 for the second, prespecified in another cohort of that study and applied to this cohort). No published value was changed or recomputed. Fig. 4b shows them next to our results for the 28 analyzed patients (25 pre-operative and 12 post-operative plasma samples). Plasma samples below the input-quality criterion are marked and are not counted in agreement statistics. Agreement between two calls was counted over the plasma samples evaluable by both and summarized by the concordant fraction and Cohen’s kappa; kappa is reported only where both calls being compared have positive and negative results (12 of the comparisons have none). For a combined published call, a plasma sample was positive when either classifier was positive and negative only when both were available and negative.

#### Treatment monitoring (Fig. 4c)

For 3 in-house patients with stage IV lung cancer on systemic therapy, cSNV VAF and NMSR of each plasma sample are plotted against days from the first plasma draw, with the radiological progressions of the clinical record.

#### Comparison with published tumor fraction (Fig. 4d)

The original study of the prostate cohort reported a copy-number-based tumor fraction for every plasma genome. The raw cSNV VAF was compared with it for plasma samples with tissue-informed markers and for later plasma samples of the patients with plasma-informed markers (37 plasma genomes: 13 tissue-informed and 24 baseline-plasma-informed). For clonal heterozygous markers in diploid regions the expected relation is VAF = tumor fraction / 2, drawn as the reference line. Agreement was summarized by Pearson and Spearman correlation and by Deming (orthogonal) regression.

### Statistical analysis

Proportions (false-positive rates, detection rates) are given with exact binomial (Clopper–Pearson) bounds: one-sided 95 % upper bounds for false-positive rates and two-sided 95 % intervals for detection rates. Upper bounds and intervals of Poisson rates are exact (Garwood); two Poisson rates were compared by the exact conditional test. Experimental limits of detection were estimated by probit regression of detection on log10 expected tumor fraction. Agreement between quantitative measurements was summarized by Pearson correlation (of log10 values where stated), Spearman rank correlation and Deming regression with an error-variance ratio of 1, with percentile bootstrap intervals for the slope; agreement between calls by Cohen’s kappa. Dependence of LoD95 on depth or on informative molecules was estimated by linear regression on log10 values. Bootstrap intervals are percentile intervals. No correction for multiple comparisons was applied beyond the spending of the significance level in the cumulative analysis. Analyses were performed in R v4.0.0.

### Ethics

The collection and analysis of in-house samples were approved by the Institutional Review Board of Inha University Hospital (protocols INHAUH 2021-07-013 and 2024-05-007). Written informed consent was obtained from all participants, and the study was conducted in accordance with the Declaration of Helsinki. Public controlled-access data were used under the data access agreements of the respective datasets.

### Data availability

The public datasets are available from the European Genome-phenome Archive under accessions EGAD00001006237 (lung cohort and healthy donors) and EGAD00001008460 (prostate cohort), subject to their data access agreements; the other public data (healthy donor IH01, the COLO829 and HG008 tumor–normal pairs and the pan-cancer data of Fig. 3a) are listed with their sources in Supplementary Table S6. Per-sample results are given in Supplementary Tables S1–S9. The sequencing data of the cell lines, of the cell-line dilution mixtures and of NA12878 generated in this study are deposited in the NCBI Sequence Read Archive under BioProject PRJNA1584194. Sequencing data of the patients are available from the corresponding author on reasonable request, subject to approval by the institutional review board.

### Code availability

The analysis software (MRDid) is available from the corresponding author on reasonable request; the cloud service is at https://mrdid.inha.com.

## Acknowledgments

We thank the patients who donated the samples analyzed here. We thank the investigators and participants of the studies whose data were re-analyzed: the lung cancer cohort (21, 22) and the prostate cancer cohort (47), both obtained through the European Genome-phenome Archive under their data access agreements, the Pan-Cancer Analysis of Whole Genomes consortium (38–40), the donor of the public healthy plasma sample (32), and the providers of the reference cell lines and reference genomes (48, 49, 68). We thank Seunghyun Yu, Jaeeun Yoo, Arim Oh, Youngmin Go and their colleagues at Mondrian AI for building and operating the cloud service, and Byung Woo Yoon (Division of Medical Oncology, Gachon University Gil Medical Center) for helpful comments on the manuscript.

## Author contributions

H.-T.S. conceived the study, developed the method and the software, performed the analyses and wrote the manuscript. J.H.L. and J.-S.R. provided patient samples and clinical data and reviewed the manuscript. L.K. provided the pathology specimens. J.W.B. provided patient samples and reviewed the manuscript. H.Y.A. processed the samples. D.-E.G. contributed to software development and reviewed the manuscript. J.C. performed the cell-line experiments. J.S. and G.S.C. reviewed the manuscript.

