## Supplementary Information for "Self-calibrating whole-genome analysis of circulating tumor DNA"

### Supplementary Methods

#### Sample processing, library preparation and sequencing of the in-house samples

The in-house samples were processed at two sequencing providers and, for the libraries sequenced on Element instruments, in our laboratory or at a third provider; the kit and read configuration of each library are given in Supplementary Tables S7–S9. Where the records of an order do not name the kit, the method that the same provider described for the same sample type is given. At the first provider, the tumors of LC11–LC13 and the plasma samples of healthy donors HD-NS1 and HD-NS2 were prepared with the TruSeq Nano DNA library kit (350-bp insert protocol; Illumina) and sequenced on a NovaSeq 6000 (2 × 151 bases; 2 × 101 bases for the two healthy-donor plasma samples). DNA of the FFPE tumors of LC11–LC13 was extracted at the provider; the cfDNA of the two healthy donors was sent as extracted DNA. The tumor of LC14 was prepared at the same provider from DNA extracted from FFPE sections, with the xGen cfDNA & FFPE DNA Library Prep Kit (Integrated DNA Technologies), and sequenced on a NovaSeq X (2 × 143 bases; reads of this kit are delivered after removal of the first eight bases of each mate, which carry the molecular barcode). The extraction kits used at this provider are not recorded. At the second provider, cfDNA was extracted from 2–3 ml of plasma per draw with the QIAamp Circulating Nucleic Acid Kit (Qiagen), quantified on a Qubit 4.0 fluorometer (Life Technologies) and sized on a 4200 TapeStation (Agilent); libraries were prepared from 10 ng of cfDNA with the Twist Complete Library Preparation Kit (mechanical fragmentation; Twist Bioscience) according to the manufacturer's protocol and sequenced on a NovaSeq 6000 with S4 reagents (2 × 101 bases for the plasma samples of LC1–LC3; the read lengths of the other plasma samples of this provider, of LC11–LC14, MEL-A and MEL-B, are given in Supplementary Table S7). The matched normals of this provider (LC1–LC3, LC11–LC14, MEL-A, MEL-B; buffy coat or whole blood) were prepared with the Twist Library Preparation EF Kit (enzymatic fragmentation; Twist Bioscience) and sequenced at 2 × 151 bases; the DNA extraction kit of these normals could not be confirmed, because the provider has discontinued its sequencing service. The FFPE tumors of LC1–LC3, MEL-A and MEL-B were sent to this provider as unstained sections; DNA was extracted and whole-genome libraries were prepared with the TruSeq Nano DNA kit (Illumina) as described previously (50), and the libraries were sequenced on a NovaSeq 6000 (2 × 151 bases). Target depths were 60× for tumors, 30× for matched normals and 100× for the plasma samples of MEL-A and MEL-B. The plasma samples sequenced on Element Biosciences instruments (AVITI or AVITI24) were run with the Cloudbreak High Output kit for 2 × 150 cycles (the read lengths delivered, 2 × 149 or 2 × 150 bases, are given in Supplementary Tables S7 and S9). The libraries of healthy donor HD-AV1 and of the two plasma samples of LC13 were prepared in our laboratory with the Twist cfDNA Library Preparation Kit, the Twist TrueAmp Polymerase Mix and the Twist Universal Adapter System (unique dual indexes, without molecular barcodes; Twist Bioscience) and were sequenced by the instrument manufacturer. The library of the pre-operative plasma sample of LC3 was prepared with the same three Twist products by the third provider. For the five additional healthy donors (HD-AV2 to HD-AV6), cfDNA was extracted with the QIAamp Circulating Nucleic Acid Kit (yield 15.0–63.0 ng), libraries were prepared with the same products by the third provider, and five libraries were sequenced per flow cell on an AVITI24 with a target of 90 Gb per library; the molecular depth of each plasma sample, after duplicates are merged, is given in Supplementary Tables S7 and S9.

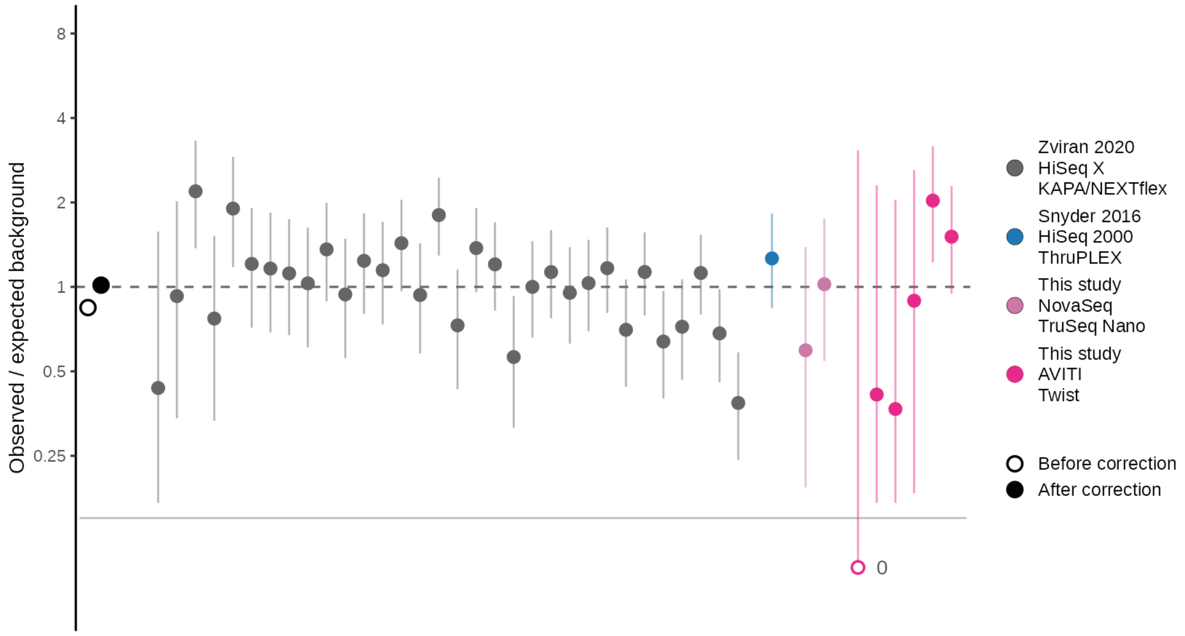


**Supplementary Figure S1. Observed and expected background at the marker positions in blank measurements.** Ratio of the alternate molecules observed at the marker positions to the number expected from the in-sample blank (902 blank measurements; 41 healthy-donor plasma samples × 22 marker sets). Black symbols, all measurements pooled, before (open) and after (filled) the class factors. Colored points, one healthy-donor plasma sample each, after the class factors, pooled over its marker sets; colors as in Fig. 1c. Open symbol on the lower strip, no observed molecule. Bars and lines, exact Poisson 95 % intervals; dashed line, ratio of 1. The class factors were estimated on the blank measurements of 36 of these plasma samples; the five plasma samples analyzed afterwards (AVITI) were not used.

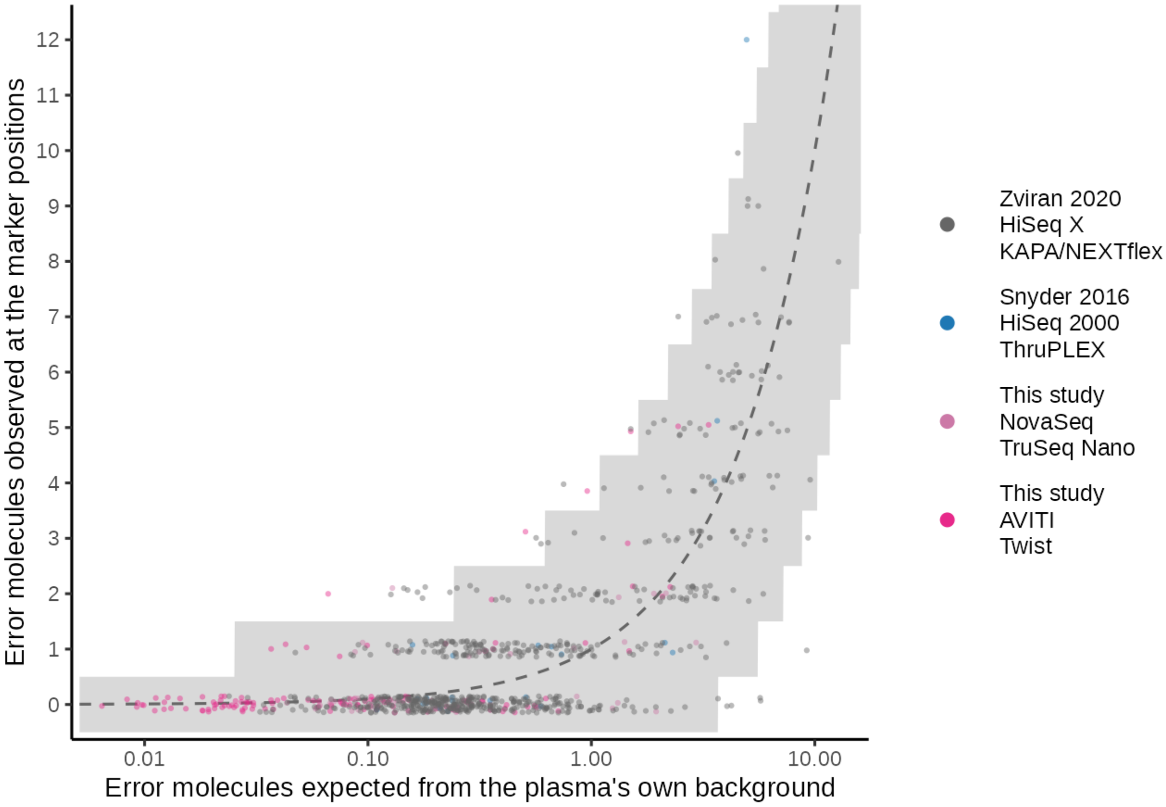


**Supplementary Figure S2. Observed and expected error molecules in single blank measurements.** Each point is one blank measurement (902 measurements). x, error molecules expected at the marker positions from the background of the same plasma sample; y, molecules observed (points displaced slightly for visibility). Dashed curve, observed equal to expected; gray area, central 95 % range of a Poisson count. Colors as in Fig. 1c.

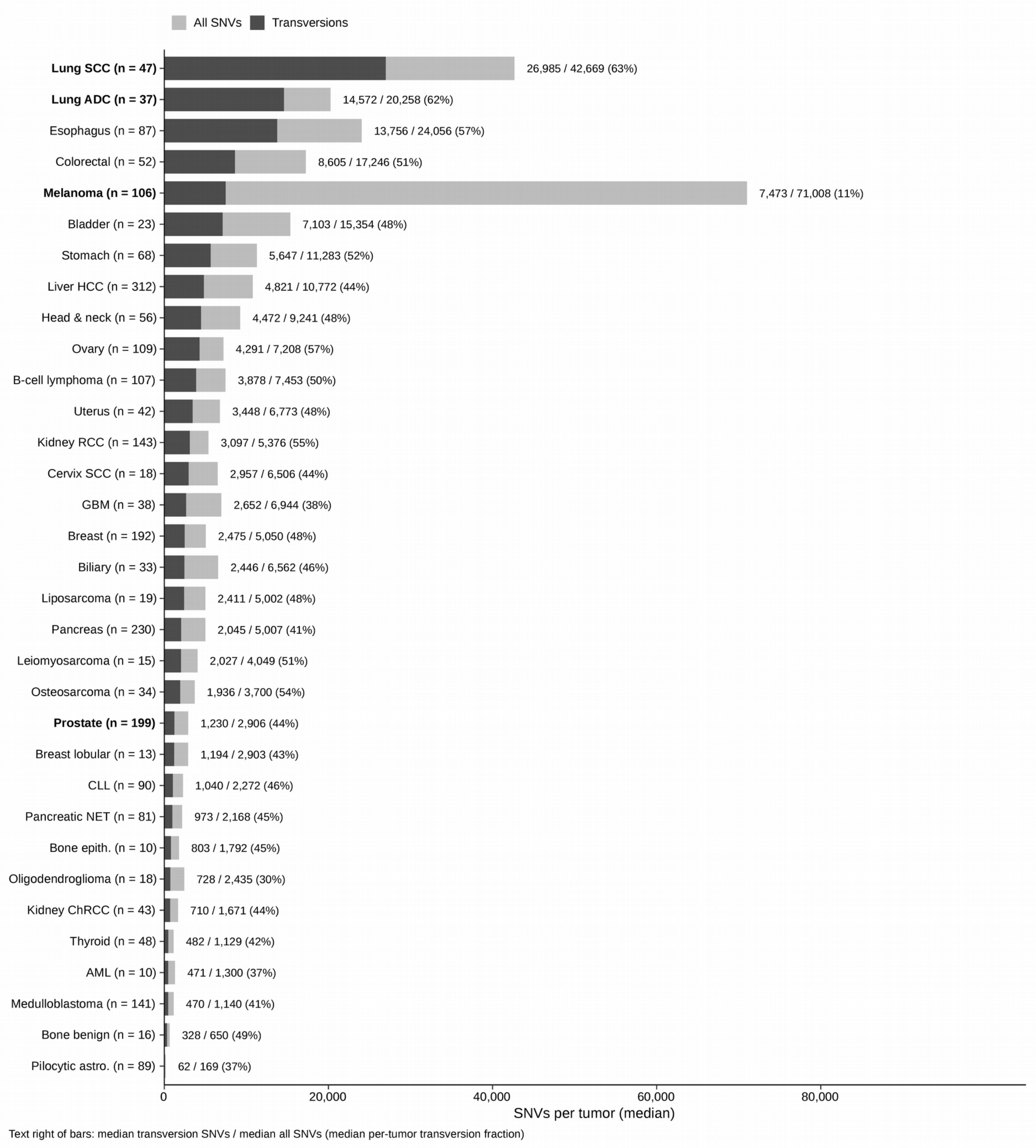


**Supplementary Figure S3. Transversions among somatic SNVs by cancer type.** Median number of somatic SNVs per tumor in public pan-cancer whole genomes (33 cancer types, 2,526 tumors; 38–40). Light bars, all SNVs; dark bars, transversions (same baseline). Text at each bar: median transversions / median of all SNVs and, in parentheses, the median per-tumor fraction of transversions. Bold labels, cancer types of this study. ADC, adenocarcinoma; SCC, squamous cell carcinoma; HCC, hepatocellular carcinoma; RCC and ChRCC, renal cell and chromophobe renal cell carcinoma; GBM, glioblastoma; NET, neuroendocrine tumor; CLL, chronic lymphocytic leukemia; AML, acute myeloid leukemia.

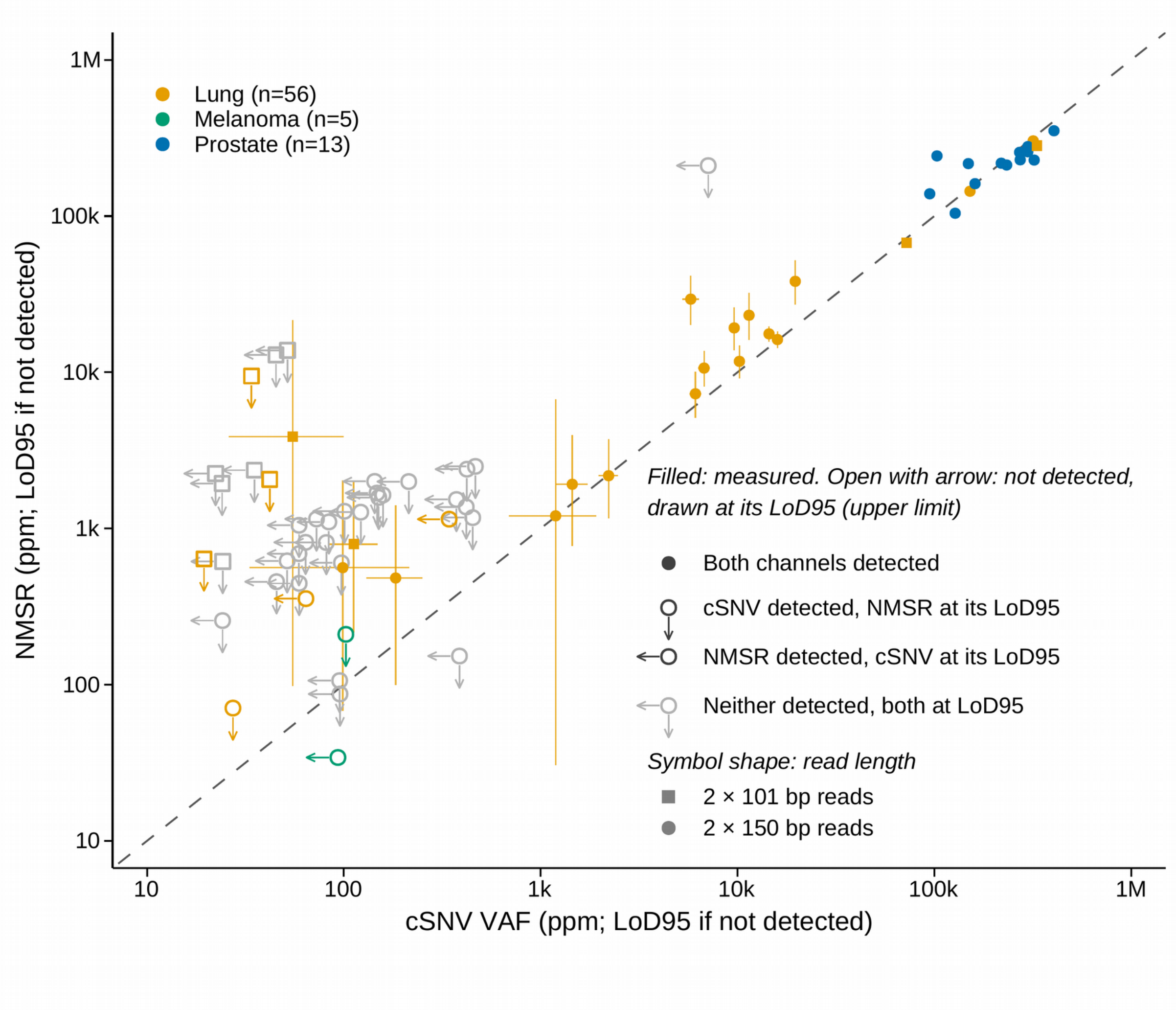


**Supplementary Figure S4. The two channels in all evaluable patient plasma samples.** cSNV VAF against NMSR for the 74 patient plasma samples evaluable for cSNV. A detected channel is drawn at its measured value; a channel that was not detected is drawn at the LoD95 of that plasma sample and marked by an arrow. Filled symbols, both channels detected; open symbols with one arrow, one channel detected; gray symbols with two arrows, neither. Colors, cancer type; squares, plasma samples sequenced with 2 × 101-bp reads; bars, 95 % intervals; dashed line, $y = x$.

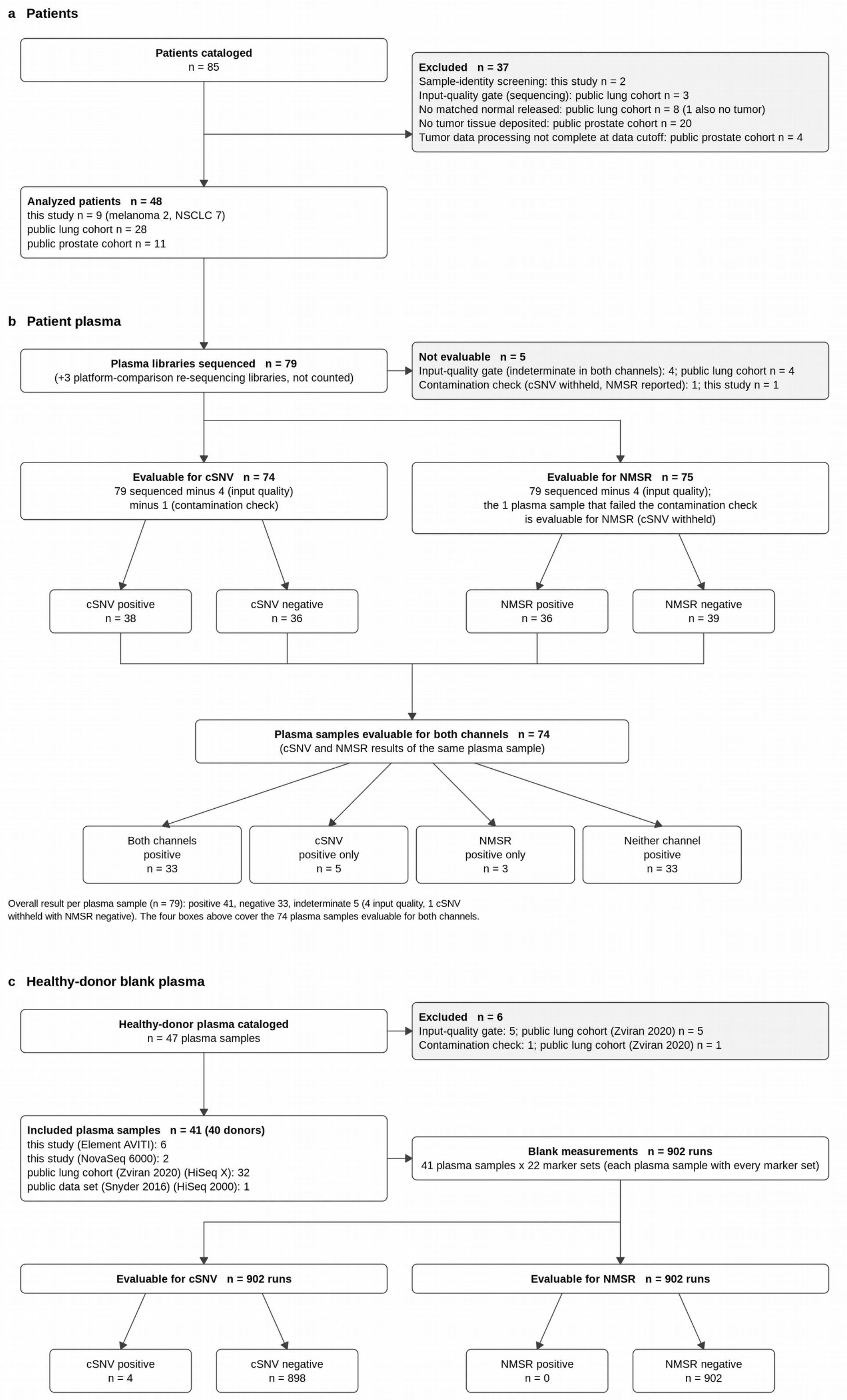


**Supplementary Figure S5. Flow of patients, patient plasma samples and healthy-donor plasma samples.** **a**, Patients cataloged, excluded (with reason and data source) and analyzed. **b**, Patient plasma samples: plasma samples evaluable and results in each channel, and the joint result for the plasma samples evaluable for both. **c**, Healthy-donor plasma samples and blank measurements. Counts are taken from Supplementary Tables S1, S4, S5, S7 and S9.

### Supplementary tables

**Supplementary Table S1. Limit-of-blank study.** S1a, one row per blank measurement (902: 41 healthy-donor plasma samples × 22 marker sets): plasma sample, marker set with its cancer type and tumor material, cSNV markers evaluated, supporting and informative molecules, P value and call, the background rate of the plasma sample with its 95 % upper bound, the blank counts, the expected background molecules before and after the class factors, NMSR-supporting molecules and call, and whether the fragment-end exclusion applied. S1b, summary: number of measurements, cSNV false positives, false-positive rate and its exact one-sided 95 % upper bound, and NMSR false positives, over all measurements (4 of 902; 0.44 %; upper bound 1.0 %) and for each plasma sample and each marker set. S1c, for each marker set: mean depth of the tumor and of the matched normal, median number of markers evaluated, observed and expected background molecules, their ratio with exact Poisson 95 % interval, and the false positives.

**Supplementary Table S2. Quantification in cell-line mixtures.** One row per measurement of the manual dilution series of Fig. 2a (120 measurements: five cell lines, eight dilution steps, three separate dilution series): cell line, dilution, replicate mix, molecular depth, markers evaluated, supporting and informative molecules, expected and measured cSNV VAF and their ratio, background rate and cSNV call, followed by the NMSR of the same mixtures (Fig. 2a): supporting molecules, denominator in fragment equivalents, NMSR in ppm, NMSR divided by the expected value and NMSR call.

**Supplementary Table S3. Dilution series.** One row per depth and dilution level of the in-silico dilution series of Fig. 2b (872 mixtures): molecular depth, nominal level, expected tumor fraction, number of mixtures, number detected and detection rate, and, per depth, the LoD95 with its 95 % confidence interval and the common probit slope (29.7, 18.2, 12.2, 9.2 and 8.1 ppm at 30×, 60×, 120×, 180× and 300×; slope 3.87).

**Supplementary Table S4. Results per plasma sample.** One row per plasma library (79 patient plasma samples, of which 74 are evaluable for cSNV and 75 for NMSR, and the 3 libraries of patient plasma re-sequenced on AVITI, which are marked in library_role and are not counted a second time). Columns give, for cSNV, the markers evaluated, supporting molecules k, informative molecules D, VAF with 95 % interval, background-subtracted VAF, background rate, expected background molecules, P value, call and per-sample LoD95; for NMSR, supporting molecules, denominator, NMSR, LoD95 and call; and the overall call with its basis (41 positive, 33 negative, 5 indeterminate), the class of time point, and whether the fragment-end exclusion applied (and by which test). Values are in ppm unless a column name states otherwise. The summary statistics of the text are computed over the plasma samples evaluable for the channel.

**Supplementary Table S5. Patients and tissue samples.** One row per cataloged patient (85; 48 analyzed, 37 not analyzed, with the reason for exclusion). Columns give the cohort, source and accession, cancer type and stage, tumor tissue type, sequencing instrument and mean depth of the tumor and of the matched normal (with the basis on which the instrument was assigned), the number of plasma samples sequenced and evaluable for cSNV, the numbers of cSNV transversion markers called and evaluated (median over the patient's plasma samples), of phased pairs evaluated and remaining after the control filter, and of SV junctions passing quality control, and the result of the tumor–normal identity check. The columns tumor_provider, tumor_library_kit, normal_provider and normal_library_kit give the laboratory that prepared the library ("provider A", "provider B", "third provider", "in-house laboratory" for the libraries prepared here and sequenced by the instrument manufacturer, "public data set" for published data; "inferred from instrument and index format" where the provider is assigned from the sequencer and index format alone) and the library kit; where the records of an order do not name the kit, the kit is that of the provider's method description for the same sample type (plasma, matched normal) or of the earlier publication (50) (FFPE tumors); "not stated in the source" means that the original publication does not name it. "NA" in the provider and kit columns of this table marks patients who were not analyzed.

**Supplementary Table S6. Public datasets.** One row per public dataset used: citation, dataset and accession or location, what was used in this study (tumor–normal pairs, plasma samples, healthy-donor plasma samples, cell-line pairs, pan-cancer variant counts), access type, and whether the terms of access restrict redistribution of per-sample derived values.

**Supplementary Table S7. Plasma samples.** One row per plasma library of the analyzed patients (79 patient plasma samples and 3 libraries re-sequenced for the platform comparison, marked in the column library_role). Columns give the time point and day relative to its reference, instrument, library kit, read configuration, raw yield, mean depth, molecular depth and overlap fraction, the results of the input-quality, identity and contamination checks, whether the plasma sample is evaluable for each channel (with the reason if not), and the figures in which it appears. The columns provider and library_kit are as in Supplementary Table S5. For the public lung cohort the library kit of each plasma library is taken from Supplementary Table 3 of the original publication (21).

**Supplementary Table S8. Quality-control detail per sequencing library.** One row per library (tumor, matched normal, patient plasma and healthy-donor plasma; 225). Columns give instrument, read configuration, raw yield, mean and molecular depth, duplication rate, fraction of bases with quality ≥ 30, mapped fraction, median insert size, identity concordance, contamination estimate, the end-artifact flag, the overall result of quality control and a note. The columns provider and library_kit are as in Supplementary Table S5. For the public lung cohort the library kit of each plasma library is taken from Supplementary Table 3 of the original publication (21). overall_qc gives the result of the input-quality, identity and contamination criteria (pass, fail, or warn for an identity value of 0.90–0.95

or a contamination estimate of 0.3–1 %); qc_warnings lists every warning condition a library meets (Q30 below 85 %, modal read length below 150 bp, identity 0.90–0.95, contamination 0.3–1 %), which does not change a pass. q30_pct_gate and read_length_modal_gate are measured on aligned reads sampled from fixed genomic windows and are the quantities tested by the input-quality criterion; q30_pct_fastp is the fraction of bases with quality ≥ 30 among all raw reads of the library.

**Supplementary Table S9. Healthy-donor plasma samples.** One row per healthy-donor plasma sample considered as blank material (41 used, 6 excluded, with the reason). Columns give source and accession, instrument, library kit, read configuration, yield and depth, the results of the input-quality and contamination checks with the contamination estimate, the library-level end-artifact flag, and the number of marker sets tested. The columns provider and library_kit are as in Supplementary Table S5. For the public lung cohort the library kit of each plasma library is taken from Supplementary Table 3 of the original publication (21).
